# Plasma Proteomic Profiles and Incident Aneurysmal Subarachnoid Hemorrhage: A Competing-Risk Screening Analysis of the UK Biobank

**DOI:** 10.64898/2026.12.07.26369893

**Authors:** Gabriel Torrealba-Acosta, Javier Calvo-Marín, Shu Yang, Miriam Treggiari, Daniel T. Laskowitz, Brian Mac Grory, Silvia Hernández-Durán, Michael W. Lutz

## Abstract

**Background:** Circulating markers that precede aneurysmal subarachnoid hemorrhage (aSAH) remain poorly defined. A prior UK Biobank proteomic analysis identified SLAMF1 and NINJ1 using standard Cox regression, which does not account for competing mortality. We sought plasma proteins associated with incident aSAH using a competing-risks framework and explored whether any such protein mediates the effect of age on aSAH risk.

**Methods:** In UK Biobank participants with baseline Olink proteomics and no prior subarachnoid hemorrhage, follow-up extended from a single blood draw to incident aSAH (ICD-10 I60–I60.8 in hospital and death records), death (competing risk), loss to follow-up, or December 31, 2022 (primary horizon, 15 years). We screened 2,721 proteins using Fine-Gray subdistribution hazard models adjusted for age, sex, ancestry, diabetes, hypertension, dyslipidemia, and smoking, with false discovery rate (FDR) correction. The FDR-significant protein entered exploratory mediation analysis using cumulative incidence pseudo-observations. Sensitivity analyses varied the horizon and adjusted for estimated glomerular filtration rate (eGFR).

**Results:** Of 52,923 participants, 129 developed incident aSAH within 15 years and 5,668 died before aSAH. CHCHD6, a mitochondrial cristae-organizing protein, was the only protein reaching panel-wide FDR significance (subdistribution hazard ratio per SD, 1.23 [95% CI, 1.12– 1.35]; q=0.044), and the evidence strengthened as follow-up lengthened. eGFR adjustment did not change the estimate but raised the q value to 0.14. SLAMF1 and NINJ1 were not associated with incident aSAH. A 10-year increase in age was associated with 9.5 additional aSAH cases per 10,000 people over 15 years (95% CI, 3.4–15.9), of which approximately 0.8 per 10,000 (95% CI, 0.2–1.6) operated through CHCHD6; this age-related rise in CHCHD6 was largely explained by lower eGFR.

**Conclusions:** CHCHD6 emerged as a candidate risk marker for incident aSAH, possibly reflecting mitochondrial stress, cellular injury, or immune-cell activation involving the vessel wall. This hypothesis-generating finding requires independent validation.

## Introduction

Non-traumatic subarachnoid hemorrhage (SAH), most often resulting from rupture of an intracranial aneurysm (aneurysmal SAH [aSAH]), is the third most common subtype of stroke, yet carries a disproportionate burden of mortality and long-term disability.^1, 2^ Worldwide incidence is approximately 6.1 per 100,000 person-years, with marked regional variation.^1^ Despite modest declines in incidence over recent decades, which have paralleled falling population blood pressure and smoking prevalence,^3^ SAH remains a devastating event, with up to 26% of patients dying before reaching the hospital,^1^ and in-hospital case fatality showing little improvement over the past two decades (13.7% in 2006 to 13.1% in 2018 in the United States; 19%–20% globally in 2021).^2^

Epidemiologically, SAH occurs more frequently in women and shows a strong age-related gradient, with incidence rising after age 55.^1, 2^ Beyond these demographic patterns, twin and Mendelian randomization (MR) studies indicate that smoking and higher blood pressure causally increase the risk of SAH, with genetic predisposition to either associated with 1.5- to 3-fold higher odds of SAH.^4, 5^ This provides a strong foundation for population-level prevention but does not, by itself, resolve the more difficult clinical problem of individualized risk assessment.

In clinical practice, identifying which patients with unruptured intracranial aneurysms (present in an estimated 2%–5% of the population, and affecting approximately 6.7 million people in the United States) face the highest risk of rupture remains unresolved.^6^ Family history is a rare but important risk factor: individuals with two or more first-degree relatives with intracranial aneurysms have an approximately 12% prevalence of harboring an aneurysm, and radiological screening every 5 to 7 years is considered cost-effective in this group, reflecting a recognized heritable component of aneurysm formation.^1^ However, most intracranial aneurysms arise in individuals without a known family history, for whom this criterion is uninformative. No single clinical or radiographic variable reliably predicts rupture, motivating growing interest in multidimensional risk models that combine clinical, morphological, and radiographic features,^6, 7^ and, increasingly, molecular data such as genetic risk scores.^8^

Proteomic profiling has begun to expand insight into the biology of SAH after the hemorrhagic event itself. A growing body of work has implicated proteins related to neuroinflammation, oxidative injury, and brain-tissue breakdown in the clinical course that follows aneurysmal rupture.^9–12^ These post-rupture studies have meaningfully advanced the understanding of secondary injury and recovery, but by design they cannot inform the risk of rupture. The only prior UK Biobank proteomic analysis of SAH risk, which identified SLAMF1 and NINJ1, used standard Cox regression,^13^ which treats death as ordinary censoring rather than as a competing event and yields non-collapsible hazard ratios that are unsuitable for mediation analysis.^14^ Therefore, using a competing-risks framework that accounts for competing mortality, we sought to determine whether plasma proteins measured before any cerebrovascular event are associated with incident aSAH and, as an exploratory aim, whether any such protein mediates the effect of age on aSAH risk.

## Methods

### Data Source and Study Population

For this retrospective analysis of prospectively collected data, we used the UK Biobank, a prospective cohort of over 500,000 UK adults aged 40 to 69 years at recruitment (2006–2010), with linked hospital admission and national death-registry follow-up and, in a subset, baseline plasma proteomic profiling.^15^ Proteomic profiling was performed using the Olink Explore platform (proximity extension assay across inflammation, oncology, cardiometabolic, and neurology panels), yielding relative, log2-normalized protein expression (NPX) values for thousands of circulating proteins.^16^

We restricted the analytic cohort to participants with available baseline proteomic data and excluded participants with documentation of non-traumatic SAH, death, or loss-to-follow-up date preceding their baseline assessment date (i.e., implausible event sequencing, most often reflecting SAH events curated from historical hospital records predating UK Biobank enrollment). The candidate panel comprised 2,721 proteins. Protein levels were measured once, in a single plasma sample collected at the baseline assessment visit (2006–2010); no repeat measurements were analyzed. Each model was fitted to participants with complete data for the protein and all covariates (complete-case analysis; Supplemental Methods S5). This was a full-cohort, time-to-event analysis in which all eligible participants contributed follow-up from baseline; comparisons of participants who did and did not develop aSAH (Table 1) are descriptive. Full details of cohort ascertainment, UK Biobank data-field provenance, and data-governance procedures for this extract are provided in the Supplemental Methods (sections S1– S5).

**Table 1.** Baseline characteristics of participants with and without incident aSAH.

| **Characteristic** | **Incident aSAH (n=129)** | **No incident aSAH (n=52,794)** | **Total (N=52,923)** |
|---|---|---|---|
| Age at recruitment, mean (SD) | 59.1 (7.2) | 56.8 (8.2) | 56.8 (8.2) |
| Females, n (%) | 78 (60.5%) | 28,450 (53.9%) | 28,528 (53.9%) |
| Ancestry, n (%) |  |  |  |
| White | 124 (96.1%) | 49,464 (93.7%) | 49,588 (93.7%) |
| Asian | 3 (2.3%) | 1,125 (2.1%) | 1,128 (2.1%) |
| Black | 2 (1.6%) | 1,210 (2.3%) | 1,212 (2.3%) |
| Diabetes, n (%) | 6 (4.7%) | 3,011 (5.7%) | 3,017 (5.7%) |
| Hypertension, n (%) | 45 (34.9%) | 16,404 (31.1%) | 16,449 (31.1%) |
| Dyslipidemia, n (%) | 35 (27.1%) | 12,156 (23.0%) | 12,191 (23.0%) |
| Smoking, n (%) |  |  |  |
| Never | 52 (40.3%) | 28,584 (54.1%) | 28,636 (54.1%) |
| Former | 42 (32.6%) | 18,408 (34.9%) | 18,450 (34.9%) |
| Current | 34 (26.4%) | 5,548 (10.5%) | 5,582 (10.5%) |
| Follow-up, years, median [IQR] | 7.53 [4.18–10.87] | 13.78 [13.05–14.53] | 13.77 [13.05–14.53] |

Hypertension and dyslipidemia were defined from self-reported diagnosis or medication use (Supplemental Methods S5). Ancestry and smoking categories do not sum to the column totals because of missing data (ancestry, n = 995; smoking status, n = 255; diabetes, n = 228). Abbreviations: aSAH = aneurysmal subarachnoid hemorrhage; IQR = interquartile range; SD = standard deviation.

### Outcome Definition and Follow-Up

The primary outcome was incident aSAH occurring after the baseline assessment date, ascertained from linked Hospital Episode Statistics and national death-registry records using ICD-10 codes I60 and I60.0–I60.8; the unspecified code I60.9 was excluded to improve specificity for aneurysmal etiology, and traumatic SAH codes were not included (the ICD-10 codes and UK Biobank data fields used to define this outcome are listed in Supplemental Methods S3 and Table S1). This code-based definition does not require angiographic or surgical confirmation of a ruptured aneurysm and cannot exclude rare non-aneurysmal causes, such as perimesencephalic hemorrhage, coded as I60.8 (see Limitations). Participants were followed from baseline assessment to the earliest of incident aSAH, death from any cause (treated as a competing event), loss to follow-up (including withdrawal), or administrative censoring.

Administrative censoring was set at December 31, 2022, matching the documented UK Biobank hospital/death-registry linkage cutoff used previously for this data resource.^13^ Because baseline visits spanned 2006–2010, potential follow-up varied by participant (maximum 16.8 years); for the primary analysis, follow-up was truncated at 15 years after baseline (τ = 15 years).

## Statistical Analysis

### Fine-Gray Subdistribution Hazard Screen

We screened all proteins in the panel using Fine-Gray subdistribution hazard models,^17^ which treat death as a competing event rather than as ordinary censoring. Each model covered the 15 years after the participant’s baseline visit (τ = 15 years) and was adjusted for age, biological sex, self-reported ancestry, diabetes, hypertension, dyslipidemia, and smoking status (never/former/current), all ascertained at baseline (definitions in Supplemental Methods S5).

This covariate set was prespecified to mirror the prior UK Biobank proteomic analysis of SAH,^13^ enabling direct comparison. Cluster-robust standard errors (SEs) accounted for the person-period expansion induced by Fine-Gray weighting, and Benjamini–Hochberg (BH) false discovery rate (FDR) correction was applied across the full panel. Because NPX is a relative, log2-scaled measure of abundance specific to each assay rather than an absolute concentration, hazard ratios (HRs) are reported per standard deviation (SD) increase in each protein’s NPX value, obtained by rescaling the model estimates by that protein’s SD in its analysis sample (a linear transformation that leaves test statistics, p-values, and q-values unchanged).

In sensitivity analyses, we repeated the screen at τ = 10 and 12 years and at the maximum observed follow-up (16.8 years), and the mediation analysis at τ = 10 and 12 years (Table S2), and compared the cumulative incidence of aSAH estimated by 1 − Kaplan–Meier (treating death as censoring) with the Aalen–Johansen estimator. For proteins reaching FDR significance, we refitted the association as a cause-specific Cox model (death censored) and separately in men and women (Table S4). Because circulating protein levels depend partly on kidney function, we added estimated glomerular filtration rate (eGFR) to these models, using the CKD-EPI 2021 creatinine–cystatin C equation,^18^ with the creatinine-only equation and a natural spline as alternatives; restricted them to participants with normal kidney function (eGFR ≥90 mL/min/1.73 m²; KDIGO category G1);^19^ and repeated the full-panel screen with eGFR adjustment. Finally, we compared participants in the top quartile of protein level with those in the lower three quartiles using propensity-score-weighted Fine-Gray models (propensity score including eGFR; stabilized inverse-probability and overlap weights), and calculated E-values to quantify how strong unmeasured confounding would need to be to explain away the association^20^ (Supplemental Methods S7; Tables S5 and S6).

We tested proteins reaching FDR significance for protein × smoking effect modification using a joint 2-degree-of-freedom Wald test with cluster-robust SEs. Smoking was handled through covariate adjustment and interaction testing rather than stratification, because the limited number of aSAH events (n = 129) would leave stratified subgroups underpowered for a full-panel screen.

### Mediation Analysis

Proteins reaching FDR significance in the Fine-Gray screen were carried forward to an exploratory mediation analysis. Because hazard-based effect measures (such as Fine-Gray subdistribution and Cox HRs) are non-collapsible and require proportionality assumptions that are unsuitable for a product-of-coefficients mediation decomposition,^14^ we re-expressed each candidate’s association with aSAH risk on the absolute-risk scale using the Aalen–Johansen cumulative incidence function (CIF), estimated via jackknife pseudo-observations^21, 22^ at the same τ = 15-year horizon. This approach was previously validated against Fine-Gray in an analogous competing-risks setting.^23^ Mediation was estimated using linear regression on these pseudo-observations (age → protein; protein → CIF pseudo-value | age), adjusting for the same covariates. Because pseudo-observations are correlated by construction, we report heteroskedasticity-consistent (HC0 sandwich) SEs throughout. We estimated natural direct (NDE), natural indirect (NIE), and total effects (TE) using the product-of-coefficients method, with uncertainty obtained via bootstrap (2,000 resamples), recomputing pseudo-observations within each resample. NDEs and NIEs are identified only if no mediator–outcome confounder is affected by the exposure.^24^ Kidney function declines with age and is associated with circulating protein levels; if it also affected aSAH risk, it would be such a confounder, and the NIE would not be identified. We therefore examined whether the age–protein association persisted after adjustment for eGFR and whether eGFR was associated with aSAH (Table S5), and we regard the mediation analysis as exploratory.

### Genetic Triangulation via Mendelian Randomization

As an additional test of causality for any protein that reached significance in the mediation analysis, we planned to conduct two-sample MR using publicly available cis-protein quantitative trait locus (pQTL) instruments paired with published intracranial aneurysm/aSAH genome-wide association study summary statistics. We searched the OpenGWAS catalog (4,489 datasets, including the INTERVAL^25^ and Suhre^26^ proteomics studies) and its genotype-phenotype map (gpmap) resource,^27^ together with three additional large-scale plasma-proteome studies (UKB-PPP,^16^ deCODE,^28^ and the Fenland Study^29^), for a genome-wide significant cis-pQTL. Instrument–outcome associations were obtained from two samples that do not include UK Biobank participants: (1) the aSAH-only, UK Biobank-excluded summary statistics from Bakker et al.,^30^ in which cases had an intracranial aneurysm confirmed by imaging or surgery; and (2) FinnGen Release 13,^31^ using the register-based SAH endpoint I9_SAH, which is derived from hospital-discharge and cause-of-death codes for nontraumatic SAH (ICD-10 I60 and earlier-revision equivalents) without aneurysm confirmation (4,365 cases, 446,966 controls). Causal estimates were obtained with the Wald ratio and combined across the two non-overlapping outcome samples by fixed-effect inverse-variance-weighted meta-analysis (Supplemental Methods S6).

Analyses were performed in R (version 4.6.0). This study is reported in accordance with the Strengthening the Reporting of Observational Studies in Epidemiology (STROBE) guideline and, for the Mendelian randomization analysis, its STROBE-MR extension; completed checklists are provided in the Supplemental Material.

## Ethical Approval and Informed Consent

The UK Biobank study was approved by the North West Multi-centre Research Ethics Committee (reference 11/NW/0382), and all participants provided written informed consent at enrollment. This analysis was conducted under UK Biobank Application 181413 using de-identified data, and no additional institutional review board approval was required. The MR analysis used publicly available summary statistics.

## Data Availability

UK Biobank data are available to approved researchers through application to UK Biobank (ukbiobank.ac.uk); the individual-level data used in this study cannot be shared by the authors under the terms of the UK Biobank access agreement. Summary statistics for the MR outcome samples are publicly available from the original publications and from FinnGen. All analysis code, including package versions and the random seed used for bootstrap resampling, will be made publicly available in a GitHub repository upon publication. Dr Torrealba-Acosta had full access to all the data in the study and takes responsibility for its integrity and the data analysis.

## Results

### Study Population

Of 53,013 UK Biobank participants with Olink Explore proteomics measurements, 52,923 remained after excluding participants whose SAH, death, or loss-to-follow-up date preceded their baseline assessment. During follow-up through December 31, 2022 (median 13.8 years; IQR 13.1–14.5), 129 participants developed incident aSAH, at a median of 7.5 years (IQR 4.2– 10.9) after their baseline blood draw, and 5,684 died before an aSAH event; at the 15-year analytic horizon used throughout, 129 aSAH events and 5,668 competing deaths had occurred (Table 1). Compared with participants who did not develop aSAH, incident cases were more often female (60.5% vs. 53.9%), more likely to be current smokers at baseline (26.4% vs. 10.5%), and older at baseline (mean 59.1 vs. 56.8 years).

### Proteome-Wide Fine-Gray Screen

We screened the full 2,721-protein panel against the subdistribution hazard of aSAH using Fine-Gray models adjusted for age, sex, ancestry, diabetes, hypertension, dyslipidemia, and smoking status. A single protein, CHCHD6, reached FDR significance (43,376 participants with complete data and 108 aSAH events; HR per SD 1.23, 95% CI 1.12–1.35, p = 1.6×10⁻⁵, q = 0.044; Figure 1; Table S3). The SD of CHCHD6 was 0.30 NPX units, so this corresponds to an HR of 2.00 per 1-unit NPX increase, that is, per twofold higher relative abundance. We then tested for CHCHD6 × smoking effect modification on the Fine-Gray scale and found no interaction (Wald χ² = 3.26, df = 2, p = 0.20). SLAMF1 and NINJ1, the proteins reported in the prior UK Biobank analysis,^13^ were not associated with incident aSAH (HR per SD 1.06, 95% CI 0.89–1.26, and 1.06, 95% CI 0.89–1.25; q > 0.99 for both), including in cause-specific Cox models that, like that analysis, treated death as censoring (Table S5, panel D).

**Figure 1.**
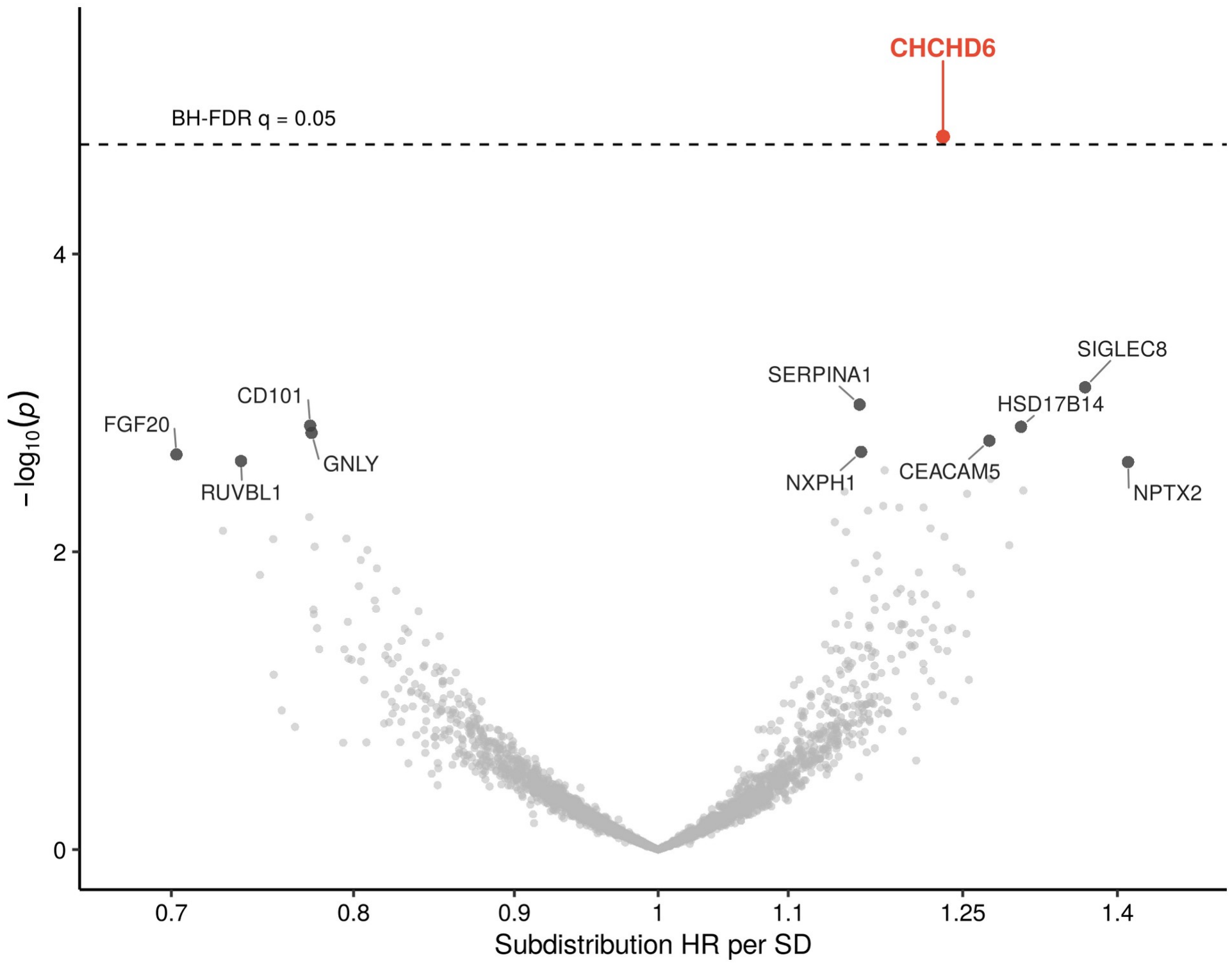
Discovery screen for candidate aSAH-associated proteins. Volcano plot of subdistribution HRs per SD increase in protein level (log scale) versus association p-values (−log₁₀ scale) from Fine-Gray competing-risks regression relating baseline plasma levels of 2,721 Olink-measured proteins to 15-year incident aSAH, treating death as a competing event and adjusting for the prespecified covariate set. The dashed line marks the BH FDR threshold (q = 0.05). CHCHD6 (red) was the only protein to surpass this threshold (subdistribution HR per SD 1.23, p = 1.6×10⁻⁵, q = 0.044). The 10 proteins with the next-smallest p-values are labeled (all q > 0.6; see Table S3). Abbreviations: aSAH = aneurysmal subarachnoid hemorrhage; BH = Benjamini–Hochberg; FDR = false discovery rate; HR = hazard ratio; SD = standard deviation.

### Sensitivity Analyses

To assess whether this finding was sensitive to the choice of follow-up horizon, we repeated the Fine-Gray screen at τ = 10 and at τ = 12 years and at the maximum observed follow-up (16.8 years; Table S2). CHCHD6’s association strengthened monotonically in statistical confidence as events accumulated, from q = 0.816 at τ = 10 years (69 analyzed events) to q = 0.519 at τ = 12 years (93 events) to q = 0.044 at τ = 15 years (108 events), reaching FDR significance only once the full complement of events was captured; the result was unchanged at the maximum observed follow-up (108 events, q = 0.044), and the natural indirect effect via CHCHD6 was directionally consistent at τ = 10 and 12 years. Two proteins (PTP4A3, a protein tyrosine phosphatase implicated in cell migration and angiogenesis,^32^ and RAP1A, a small GTPase that regulates integrin activation and endothelial barrier function^33^) reached FDR significance at τ = 10 years only. In the full cohort, 1 − Kaplan–Meier overestimated the 15-year cumulative incidence of aSAH by 5% relative to the Aalen–Johansen estimator (1.4 per 10,000). In the CHCHD6 analysis set, the cause-specific Cox hazard ratio for CHCHD6 was similar to the subdistribution HR (HR per SD 1.24, 95% CI 1.11–1.39; p = 1.6×10⁻⁴), and the CHCHD6 association was similar among men (19,926 participants, 41 events; HR 1.29, 95% CI 1.05–1.59; ancestry collapsed to White versus other because of sparse events) and women (23,450 participants, 67 events; HR 1.20, 95% CI 1.10–1.31) analyzed separately (Table S4; Figure S2).

Among the 41,185 participants (106 events) with eGFR data, the CHCHD6 estimate was essentially unchanged after adjustment for eGFR (HR per SD 1.23 vs. 1.24 without eGFR; 95% CI 1.11–1.36; p = 5.1×10⁻⁵) and with the creatinine-only equation or a spline term. eGFR itself was not associated with aSAH (HR per 10 mL/min/1.73 m² 0.92, 95% CI 0.80–1.07; p = 0.28). In the eGFR-adjusted full-panel screen, CHCHD6 remained the top-ranked protein but did not reach FDR significance (q = 0.14). The association was similar when restricting to participants with normal kidney function (eGFR ≥90 mL/min/1.73 m²; 26,577 participants, 55 events; HR per SD 1.31, 95% CI 1.14–1.50) and was consistent in propensity-score-weighted models comparing top-quartile with lower CHCHD6 (subdistribution HR 1.86, 95% CI 1.21–2.84, with inverse-probability weights; 1.65, 95% CI 1.09–2.49, with overlap weights) (Tables S5 and S6; Figure S2).

### Exploratory Mediation Analysis

We carried CHCHD6 forward as the single candidate for the exploratory mediation analysis, testing whether it partly explains the association between age and aSAH risk. Age was strongly associated with CHCHD6 after adjustment for the prespecified covariates (β = +0.11 SD per 10-year increase; 95% CI 0.10–0.12), satisfying the exposure-mediator precondition for mediation. Using bootstrapping (R = 2,000, recomputing Aalen-Johansen pseudo-observations within each resample), the NIE of age operating through CHCHD6 was significant (0.85×10⁻⁴, 95% CI 0.18–1.65×10⁻⁴, p = 0.009; Figure 2) and remained significant after a prespecified BH correction across this estimate and the two CHCHD6 × smoking interaction tests (Fine-Gray and CIF pseudo-value scales; q = 0.027), neither of which was significant (q = 0.20 each). CHCHD6 accounted for approximately 9% of age’s total effect on 15-year aSAH risk, with most of age’s effect acting through pathways independent of this protein. However, the age–CHCHD6 association did not persist after adjustment for eGFR (β per 10-year increase, +0.11 SD without and −0.04 SD with eGFR adjustment, among participants with eGFR data), so that the indirect effect through CHCHD6 was no longer positive (Table S5; Figure S3).

**Figure 2.**
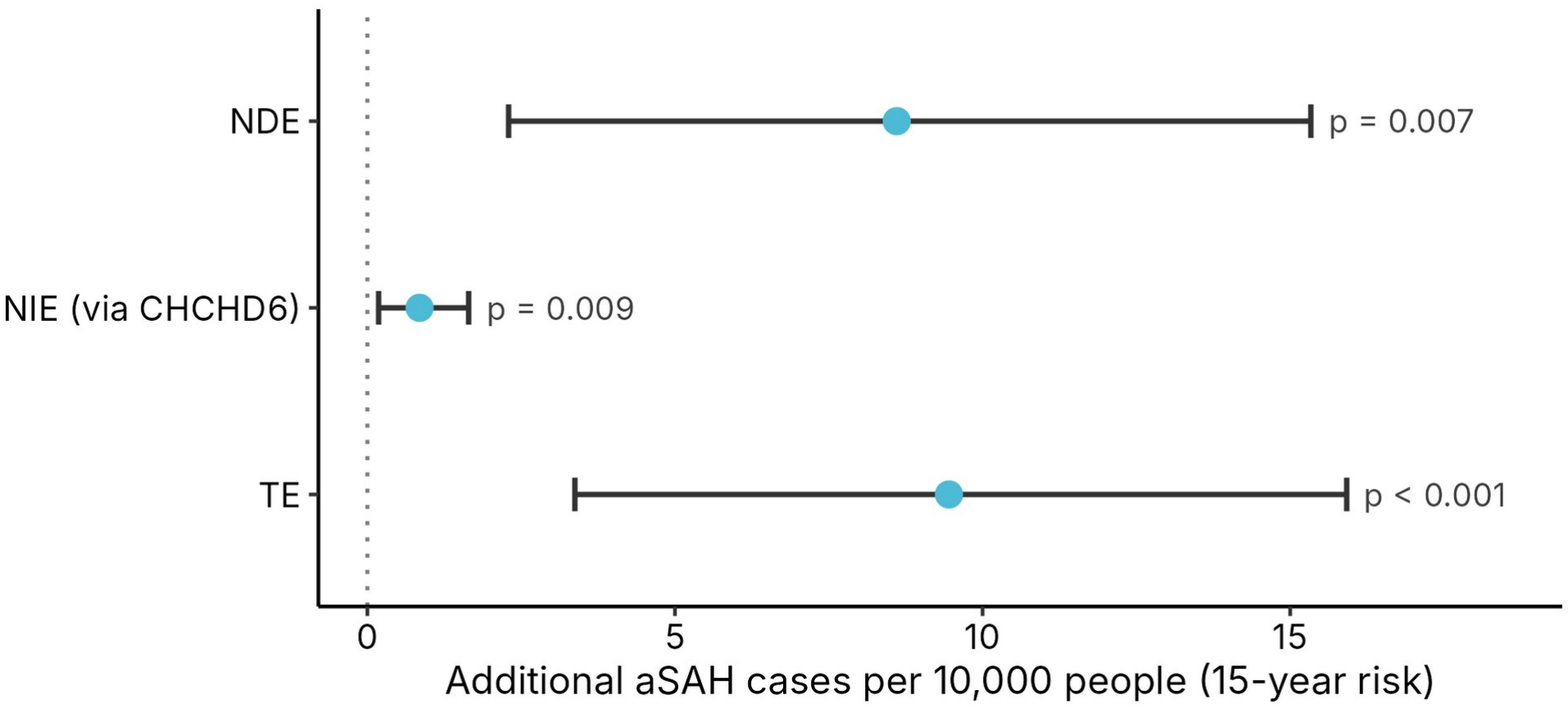
Exploratory mediation of age’s effect on 15-year aSAH risk through CHCHD6. Natural direct effect (NDE), natural indirect effect via CHCHD6 (NIE), and total effect (TE) of a 10-year increase in age on the cumulative incidence of aSAH at 15 years, estimated from Aalen-Johansen cumulative incidence function pseudo-observations under a counterfactual mediation framework, adjusted for the prespecified covariate set. Effect sizes are expressed as additional aSAH cases per 10,000 people to aid interpretation; horizontal bars denote 95% confidence intervals from a 2,000-replicate bootstrap with pseudo-values recomputed within each resample. The NIE via CHCHD6 was statistically significant (p = 0.009), indicating that a small portion of age’s effect on aSAH risk operated through CHCHD6 in this model; however, the age–CHCHD6 association did not persist after adjustment for eGFR (Table S5; Figure S3). Abbreviations: aSAH = aneurysmal subarachnoid hemorrhage; eGFR = estimated glomerular filtration rate.

### Mendelian Randomization

CHCHD6 was not measured on the SomaScan platforms used in the INTERVAL,^25^ Suhre,^26^ and Fenland^29^ studies. In deCODE,^28^ CHCHD6 had a genome-wide significant association reported only as a secondary signal at a locus whose sentinel association was assigned to a neighboring protein, PLXNA1 (plexin-A1, a transmembrane semaphorin receptor involved in axon guidance, immune-cell signaling, and cardiovascular development, encoded adjacent to CHCHD6 on chromosome 3q21)^34^. CHCHD6 is measured in UKB-PPP,^16^ which draws substantially from the same participants and platform as our discovery sample; we therefore used UKB-PPP only to select the instrument and estimate its effect on CHCHD6, with both outcome samples external to UK Biobank. The instrument, rs66763569, is a common variant (effect allele frequency ≈0.17) located approximately 5 kb upstream of CHCHD6 and a strong cis-pQTL for plasma CHCHD6 (β = -0.305, SE = 0.0099, p = 1.6×10⁻²⁰⁸; F-statistic ≈950). A colocalization analysis at this locus indicated that the same signal is also associated with PLXNA1 DNA methylation in whole blood (posterior probability of a shared causal variant, H4 ≈0.90). Genetically predicted CHCHD6 was not associated with aSAH in the Bakker sample (odds ratio [OR] per SD 0.96, 95% CI 0.73–1.25, p = 0.74) or with SAH in FinnGen (OR 1.06, 95% CI 0.88–1.27, p = 0.56), and the fixed-effect meta-analysis likewise showed no evidence of a causal effect (OR 1.02, 95% CI 0.88–1.19, p = 0.77; Figure S1).

## Discussion

In this retrospective analysis of prospectively collected data from 52,923 UK Biobank participants, CHCHD6 was the only one of 2,721 screened proteins associated with incident aSAH after accounting for competing mortality. Each SD increase was associated with an approximately 23% higher subdistribution hazard, with no evidence of effect modification by smoking; the estimate was essentially unchanged after adjustment for kidney function (HR per SD 1.23), although it no longer reached panel-wide FDR significance (q = 0.14). Given the high prevalence of unruptured intracranial aneurysms found incidentally in the general population and the devastating functional outcomes associated with aSAH, biomarkers that aid rupture-risk stratification would have important clinical implications for decisions about elective aneurysm repair.

On the absolute-risk scale, the exploratory mediation analysis showed that older age was associated with more aSAH cases over 15 years, of which approximately 9% were statistically accounted for by CHCHD6.^21, 22^ However, the rise in CHCHD6 with age was largely explained by declining kidney function, so this analysis did not identify a protein-specific aging pathway: CHCHD6 appears to lie downstream of age-related kidney decline, and whether it contributes causally to aneurysm rupture remains unknown. This does not weaken the main finding, because the association between CHCHD6 and aSAH did not depend on kidney function: it was unchanged after adjustment for eGFR, was at least as strong in participants with normal kidney function, and eGFR itself was not associated with aSAH. A recent preprint reported higher CHCHD6 expression with age in human and mouse brain tissue,^35^ so a tissue-level contribution to the age-related rise cannot be excluded.

CHCHD6 (coiled-coil-helix-coiled-coil-helix domain-containing 6, also known as MIC25) encodes a core subunit of the mitochondrial contact site and cristae organizing system (MICOS complex), physically interacting with mitofilin (MIC60/IMMT)^36^ and the outer-membrane protein SAM50^37^ to maintain cristae junction architecture, and is down-regulated in response to genotoxic stress.^36^ In normal physiology, cristae are the folds of the inner mitochondrial membrane that house the respiratory-chain complexes and ATP synthase, and the MICOS complex tethers them to the outer membrane at narrow cristae junctions; this architecture is required for efficient oxidative phosphorylation, so loss of CHCHD6 disorganizes the cristae and reduces ATP production, oxygen consumption, and cell growth.^36^ Of CHCHD6’s MICOS partners, only MIC60/IMMT was measured on the Olink panel; its association with incident aSAH was in the same direction but not statistically significant (HR per SD 1.13, 95% CI 0.97– 1.31; p = 0.11; q > 0.99), so these data were not sufficient to provide pathway-level corroboration of the CHCHD6 signal.

CHCHD6 has been studied mainly in neurodegeneration. In Alzheimer’s disease, CHCHD6 sits at the center of a feedback loop where the amyloid-beta precursor protein (APP) intracellular fragment suppresses CHCHD6 transcription, and CHCHD6 loss causes mitochondrial cristae disorganization, increased reactive oxygen species, and heightened neuronal vulnerability to amyloid toxicity.^38^ Although its role in the cerebral vasculature is unknown, CHCHD6 loss increases mitochondrial reactive oxygen species production,^38^ and excess mitochondrial reactive oxygen species promote endothelial inflammatory activation and reduce nitric oxide bioavailability, contributing to endothelial dysfunction.^39^ Mitochondria-derived reactive oxygen species can also induce uncoupling of endothelial nitric oxide synthase,^40^ and oxidative stress is among the stimuli that drive endothelial-to-mesenchymal transition, a process implicated in vessel-wall instability and dilation whose markers have been identified in cerebral aneurysms.^41^ Thus, mitochondrial dysfunction and the oxidative stress it generates are themselves a mechanism class long hypothesized to contribute to aneurysm wall degeneration and rupture.^42, 43^

Three other recent analyses have examined circulating proteins in relation to intracranial aneurysm or SAH risk using overlapping data resources: a standard Cox analysis of UK Biobank proteomic data that identified SLAMF1 and NINJ1 as risk markers for nontraumatic SAH,^13^ and two preprints that applied machine-learning risk prediction^44^ and multi-ancestry MR^45^ to intracranial aneurysm. None of these three studies identified CHCHD6, and none overlap with each other’s candidate proteins either; in our competing-risks screen, SLAMF1 and NINJ1 were not associated with incident aSAH (Table S5, panel D). These analyses differ from ours in outcome definition (from nontraumatic SAH inclusive of non-aneurysmal causes^13^ to intracranial aneurysm broadly defined, including unruptured cases^44^), follow-up (a mean of 7.06 years in the standard Cox analysis^13^ versus our 15-year horizon), assay platform (predominantly SomaScan-derived instruments in the MR preprint^45^), and, most importantly, the handling of competing mortality. Standard Cox regression treats death as ordinary censoring rather than as a competing risk, which can bias hazard estimates in a cohort where competing mortality is substantial. In our cohort, 5,668 participants died before an aSAH event, compared with only 129 incident aSAH cases over the same 15-year horizon (roughly 44 competing deaths for every aSAH event).

Given these differences and the modest event counts common to UK Biobank–based aSAH analyses, the lack of overlap among candidate proteins underscores the need for independent replication.

## Limitations

Strengths of this analysis include its large sample size, demographics consistent with patients presenting clinically with aSAH, prospective longitudinal follow-up, and a competing-risks framework suited to an older cohort with substantial competing mortality. Because CHCHD6 was identified and then carried into the mediation analysis using the same data, and no independent replication cohort was available, we present the entire CHCHD6 finding, mediation result included, as hypothesis-generating rather than confirmatory. Several limitations warrant emphasis.

First, CHCHD6 was measured once, a median of 7.5 years (IQR 4.2–10.9) before the aSAH event, so we cannot distinguish a stable, trait-like risk marker from a protein whose levels change as vascular pathology progresses toward rupture.

Second, event counts were modest: of 129 incident aSAH events in the cohort, 108 occurred among the 43,376 participants with complete CHCHD6 and covariate data who contributed to the CHCHD6 analyses, which limits power; panel-wide FDR significance also depended on the prespecified covariate set, because CHCHD6 remained the top-ranked protein with an unchanged estimate but did not reach FDR significance (q = 0.14) when eGFR was added, which mainly reduced precision. Nevertheless, CHCHD6’s association strengthened as events accumulated across follow-up horizons and was stable once the full 15-year horizon was reached (Table S2).

Third, outcomes were ascertained from ICD-10 codes without aneurysm confirmation, and the retained codes I60.8 and I60 without a subsite can capture rare non-aneurysmal SAH, such as perimesencephalic hemorrhage; this misclassification, which we could not remove because UK Biobank data access was unavailable during manuscript preparation, would be expected to bias associations toward the null.

Fourth, the analysis is associational: an unmeasured confounder would need a risk-ratio association of at least 1.77 with both CHCHD6 (per SD) and aSAH to explain away the observed estimate (E-value; 1.47 for the lower confidence limit of the eGFR-adjusted estimate),^20^ and our two-sample MR analysis was inconclusive rather than refuting: it relied on a single cis-instrument that precluded pleiotropy-robust methods and may not be specific to CHCHD6 given colocalization with PLXNA1 methylation, its outcome samples differed from our cohort in phenotype definition and population,^46^ and their case–control design does not account for competing mortality. On a common per-SD scale, the upper confidence limit of the pooled genetic estimate (1.19) lies just below the observational estimate (1.23), but these differences in instrument, outcome definition, and estimand limit direct comparison, and a multi-instrument analysis in a cohort with a comparable aSAH phenotype is a priority for validation.

Fifth, the UK Biobank’s predominantly European-ancestry, relatively healthy-volunteer composition limits generalizability, and Olink NPX values are relative quantifications that limit comparability with mass-spectrometry-based proteomic studies and with the post-rupture aSAH biomarker literature.

## Conclusions

In this UK Biobank cohort, higher baseline plasma CHCHD6 was associated with incident aSAH after accounting for the competing risk of death, a hypothesis-generating finding that requires independent replication.

## Acknowledgments

This research was conducted using the UK Biobank Resource under Application Number 181413. We thank the UK Biobank participants, and the FinnGen study and the intracranial aneurysm genome-wide association study investigators for making summary statistics publicly available. Claude (Anthropic), a generative artificial intelligence tool, was used to assist with manuscript drafting and editing, checking of statistical reasoning, and confirmation of literature citations; it was not used to perform statistical analyses, generate data, or produce results. The authors reviewed and verified all content and take full responsibility for it.

## Supplemental Material

Supplemental Methods S1–S7

Tables S1–S6

Figures S1–S3

STROBE and STROBE-MR Checklists

References 47–49

## Non-standard Abbreviations and Acronyms

aSAH: aneurysmal subarachnoid hemorrhage
BH: Benjamini–Hochberg
CHCHD6: coiled-coil-helix-coiled-coil-helix domain-containing 6
CIF: cumulative incidence function
eGFR: estimated glomerular filtration rate
FDR: false discovery rate
MICOS: mitochondrial contact site and cristae organizing system
MR: Mendelian randomization
NDE: natural direct effect
NIE: natural indirect effect
NPX: normalized protein expression
pQTL: protein quantitative trait locus
SAH: subarachnoid hemorrhage
TE: total effect
UKB-PPP: UK Biobank Pharma Proteomics Project

