## Supplementary material for "Plasma Proteomic Profiles and Incident Aneurysmal Subarachnoid Hemorrhage: A Competing-Risk Screening Analysis of the UK Biobank"


#### Contents



**Supplemental Methods** ... 2

- S1. UK Biobank: Data Governance and Access ... 2
- S2. Cohort Eligibility and Follow-Up ... 2
- S3. Outcome Ascertainment: Incident aSAH ... 2
- S4. Proteomic Data ... 3
- S5. Covariate Definitions and Missing Data ... 3
- S6. Mendelian Randomization ... 4
- S7. Kidney Function, Propensity-Score, and E-Value Analyses ... 4

**Supplemental Tables** ... 6

- Table S1. ICD-10 codes used for aSAH case ascertainment ... 6
- Table S2. Sensitivity of the CHCHD6 association to the follow-up horizon (Fine-Gray screen and mediation analysis) ... 6
- Table S3. The 20 proteins with the smallest p-values in the primary Fine-Gray screen ($\tau$ = 15 years) ... 7
- Table S4. Additional sensitivity analyses ($\tau$ = 15 years) ... 8
- Table S5. Kidney function analyses ($\tau$ = 15 years) ... 9
- Table S6. Propensity-score-weighted analyses and E-values (eGFR subset, 41,185 participants, 106 events) ... 11

**Supplemental Figures** ... 12

- Figure S1. Two-sample Mendelian randomization of plasma CHCHD6 and subarachnoid hemorrhage ... 12
- Figure S2. CHCHD6 and incident aSAH across sensitivity analyses ... 13
- Figure S3. CHCHD6 by age and kidney function (eGFR subset, n = 41,185) ... 14

**Reporting Checklists** ... 15

### Supplemental Methods

#### S1. UK Biobank: Data Governance and Access

The UK Biobank is a large-scale prospective population-based cohort that enrolled approximately 500,000 participants aged 40–69 years from across the United Kingdom between 2006 and 2010. Full details of the study design and recruitment have been described previously[47]. The UK Biobank study received ethical approval from the North West Multi-centre Research Ethics Committee (reference: 11/NW/0382), and all participants provided written informed consent at enrolment. This analysis was conducted under UK Biobank Application #181413 (Universidad de Costa Rica / Duke University). Data were extracted on 4 January 2026. No additional institutional review board approval was required, as all data were de-identified and accessed under the terms of the approved application. The present study is a retrospective analysis of these prospectively collected data.

#### S2. Cohort Eligibility and Follow-Up

The analytic cohort comprised UK Biobank participants with baseline plasma proteomic data (Olink Explore 3072 platform, Instance 0). Of 53,013 participants with Olink Explore measurements, 90 were excluded because a recorded non-traumatic subarachnoid hemorrhage (SAH), death, or loss-to-follow-up date preceded their baseline assessment date (implausible event sequencing, most often reflecting SAH events curated from historical hospital records that predated enrolment, i.e., prevalent cases). The final cohort comprised 52,923 participants.

Follow-up began at the date of the baseline assessment centre visit (field p53_i0) and ended at the earliest of incident aSAH, death from any cause (treated as a competing event), loss to follow-up, or administrative censoring on 31 December 2022, the documented Hospital Episode Statistics (HES) and death-registry linkage cutoff for this extract. Dates of death were obtained from the UK Biobank record-level death registry data (NHS England and NHS Central Register linkage), and dates of loss to follow-up from field p191. Because baseline visits spanned 2006–2010, potential follow-up ranged up to 16.8 years. For the primary analysis, follow-up was truncated at 15 years after baseline ($\tau = 15$ years); sensitivity analyses used $\tau = 10$ and 12 years and the maximum observed follow-up (Table S2). Median follow-up was 13.8 years (IQR 13.1–14.5). Within 15 years, 129 incident aSAH events and 5,668 competing deaths occurred; over the full follow-up, 129 aSAH events occurred and 5,684 participants died before an aSAH event. All 129 aSAH events occurred within 15 years of baseline.

#### S3. Outcome Ascertainment: Incident aSAH

Incident non-traumatic subarachnoid hemorrhage, referred to throughout as aSAH, was identified through linkage to two sources:

1. Hospital Episode Statistics (HES): primary and secondary diagnostic codes from all inpatient admissions.
2. National death registries: underlying and contributory causes of death.

A participant was classified as an incident case if at least one of the ICD-10 codes listed in Table S1 appeared in either source after the baseline assessment date. The code I60.9 (subarachnoid haemorrhage, unspecified) was excluded to improve specificity for aneurysmal etiology, and traumatic SAH (S06.6) was not included. The earliest qualifying event date was captured using UK Biobank-derived fields p42012 and p131360. This code-based definition does not require angiographic or surgical confirmation of a ruptured aneurysm; the retained codes I60.8 (other subarachnoid haemorrhage) and I60 recorded without a subsite can include non-aneurysmal causes such as perimesencephalic hemorrhage (see the Limitations section of the main manuscript).

#### S4. Proteomic Data

Plasma protein concentrations were measured using the Olink Explore 3072 proximity extension assay (Olink Proteomics, Uppsala, Sweden), which quantifies proteins simultaneously using dual-labelled antibody probes and next-generation sequencing[16]. Values are reported as Normalized Protein eXpression (NPX) units on a $\log_2$ scale; NPX values are relative rather than absolute quantifications. After internal quality control by Olink and UK Biobank curation, 2,721 proteins passed panel-wide quality thresholds and were included in the analysis (the number analysed varied by one or two proteins between screening stages because of per-model missingness and convergence). Proteomic measurements correspond to the single baseline blood sample collected at the assessment visit (Instance 0; UK Biobank field 30900 series); no repeat measurements were analysed. Because NPX is a relative unit specific to each protein assay, and its spread differs widely between proteins (SD range 0.08–3.30 NPX across the 2,721 proteins), hazard ratios are reported per SD increase in NPX. NPX values entered the models unscaled, and per-SD estimates were obtained by rescaling each protein’s coefficient and robust standard error by that protein’s SD in its analysis sample (per-SD HR = per-NPX HR raised to the power SD), which leaves test statistics, p-values, and q-values unchanged. For CHCHD6, the SD was 0.30 NPX (n = 43,376), so the HR of 1.23 per SD corresponds to 2.00 per 1-unit NPX increase (a twofold higher relative abundance).

#### S5. Covariate Definitions and Missing Data

All covariates were ascertained at the baseline assessment visit (Instance 0). The covariate set was prespecified to mirror the adjustment set of the prior UK Biobank proteomic analysis of SAH[13].

**Age** was obtained from field p21022 (age at recruitment, years).

**Biological sex** was obtained from field p31.

**Ancestry** was derived from self-reported ethnic background (field p21000_i0) and grouped into three categories: White, Black, and Asian. Participants reporting other or mixed ethnic backgrounds, or who did not report ethnicity (n = 995), were coded as missing and therefore excluded from adjusted models.

**Smoking status** was classified as Never, Former, or Current, derived from field p20116_i0 and supplemented by fields p20160_i0, p1239_i0, and p1249_i0.

**Diabetes** was defined as a self-reported physician diagnosis of diabetes (field p2443_i0, response "Yes").

**Hypertension** was defined as self-reported hypertension or essential hypertension (field p20002_i0_a*, all available arrays), or reported use of blood pressure-lowering medication. Medication use was identified from questionnaire responses (field p6177_i0) and individual medication records (field p20003_i0_a*, all available arrays). Gestational hypertension and pre-eclampsia were excluded from the self-reported definition.

**Dyslipidemia** was defined as self-reported high cholesterol (field p20002_i0_a*, all available arrays) or use of lipid-lowering medication, identified from questionnaire responses (field p6177_i0) and individual medication records (field p20003_i0_a*, all available arrays). Lipid measurements were evaluated separately but were not included in the primary definition.

**Missing data.** No imputation was performed. Each model was fitted to participants with complete data for the protein and all covariates. Covariate data were missing for ancestry (n = 995), smoking status (n = 255), and diabetes (n = 228). CHCHD6 was not measured, or did not pass quality control, in 8,426 participants. The CHCHD6 analyses (Fine-Gray model, mediation analysis, and sensitivity analyses) therefore used a single complete-case dataset of 43,376 participants with 108 incident aSAH events and 4,532 competing deaths within 15 years (of 129 events and 5,668 competing deaths in the full cohort).

#### S6. Mendelian Randomization

**Instrument selection.** We searched the OpenGWAS catalog (including the INTERVAL and Suhre proteomics studies) and its genotype-phenotype map resource, together with UKB-PPP[16], deCODE[28], and the Fenland Study, for a genome-wide significant cis-protein quantitative trait locus (cis-pQTL) for CHCHD6. CHCHD6 was not measured on the SomaScan platforms used by INTERVAL, Suhre, and Fenland. In deCODE, CHCHD6 had a genome-wide significant association only as a secondary signal at a locus whose sentinel association was assigned to the neighbouring gene PLXNA1. UKB-PPP, which draws substantially from the same participants and platform as our discovery sample, was therefore used only to select the instrument and to estimate its effect on plasma CHCHD6; both outcome samples were external to the UK Biobank.

**Instrument.** rs66763569, a common variant (effect allele frequency ≈0.17) located approximately 5 kb upstream of CHCHD6 on chromosome 3q21, was a strong cis-pQTL for plasma CHCHD6 ($\beta = -0.305$, $SE = 0.0099$, $p = 1.6 \times 10^{-208}$). The F-statistic, computed as $(\beta/SE)^2$, was approximately 950, indicating negligible weak-instrument bias. A colocalization analysis at this locus indicated that the same signal is also associated with PLXNA1 DNA methylation in whole blood (posterior probability of a shared causal variant, H4 ≈0.90), so the instrument may not be fully specific to CHCHD6.

**Outcome samples.** (1) Aneurysmal SAH summary statistics from Bakker et al[30] with UK Biobank participants excluded, in which cases had an intracranial aneurysm confirmed by imaging or surgery. (2) FinnGen Release 13[31], register-based endpoint I9_SAH, derived from hospital-discharge and cause-of-death codes for nontraumatic SAH (ICD-10 I60 and earlier-revision equivalents) without aneurysm confirmation (4,365 cases and 446,966 controls). Variant-outcome associations were aligned to the same effect allele as the variant-exposure association.

**Estimation.** Causal estimates were obtained with the Wald ratio (variant-outcome log odds ratio divided by the variant-exposure $\beta$) in each outcome sample and combined across the two non-overlapping samples by fixed-effect inverse-variance-weighted (IVW) meta-analysis. Estimates are odds ratios per standard-deviation increase in genetically predicted plasma CHCHD6. Because only one instrument was available, pleiotropy-robust multi-instrument methods (e.g., MR-Egger, weighted median) could not be applied. Results are shown in Figure S1.

#### S7. Kidney Function, Propensity-Score, and E-Value Analyses

These analyses were added after the primary analysis, following review by proteomics colleagues, to assess whether the CHCHD6 association could reflect kidney function or residual confounding. The prespecified analysis without kidney function remains the primary analysis.

**Kidney function.** Serum creatinine (field 30700) and cystatin C (field 30720), measured in the baseline sample (Instance 0), were used to calculate estimated glomerular filtration rate (eGFR) with the race-free CKD-EPI 2021 creatinine–cystatin C equation (primary) and the CKD-EPI 2021 creatinine-only equation[18]. Creatinine–cystatin C eGFR was available for 50,290 cohort participants, of whom 41,185 were in the CHCHD6 complete-case set (106 incident aSAH events; the eGFR subset). eGFR entered models per 10 mL/min/1.73 $m^2$, either linearly or as a natural cubic spline with 3 degrees of freedom. Normal kidney function was defined as eGFR ≥90 mL/min/1.73 $m^2$ (KDIGO category G1)[19]. Kidney impairment was uncommon: eGFR was <60 mL/min/1.73 $m^2$ in 2.8% of participants with creatinine–cystatin C eGFR (0.5%, 1.4%, and 5.0% at ages 40–49, 50–59, and 60–69 years), compared with a 5.2% prevalence of chronic kidney disease stages 3–5 among adults in the Health Survey for England 2009/10[48]. CHCHD6 was inversely correlated with eGFR (Spearman $\rho = -0.31$ for creatinine–cystatin C and $-0.20$ for creatinine-only eGFR).

In the eGFR subset we fitted (1) the primary CHCHD6 Fine-Gray model with and without eGFR, (2) Fine-Gray and cause-specific Cox models of eGFR and aSAH without CHCHD6, (3) the CHCHD6 model restricted to eGFR ≥90 and a CHCHD6 × eGFR interaction model, (4) the full-panel screen of 2,721 proteins with and without eGFR adjustment (Benjamini–Hochberg correction within each screen), (5) models for SLAMF1 and NINJ1, the proteins reported by Renedo et al[13], and (6) the mediation analysis with and without eGFR in the mediator and outcome models (2,000 bootstrap resamples; seed 42). Because eGFR is itself affected by age, it is an exposure-induced variable in the mediation setting, and natural direct and indirect effects are not identified when it is included; the eGFR-adjusted mediation estimates are therefore shown descriptively only (Table S5, panel E).

**Propensity-score weighting.** CHCHD6 was dichotomized at its upper quartile in the eGFR subset (>0.1565 NPX; 10,298 participants versus 30,887 in the lower three quartiles). The propensity score for top-quartile CHCHD6 was estimated by logistic regression on age, biological sex, ancestry, diabetes, hypertension, dyslipidemia, smoking status, and creatinine–cystatin C eGFR. We used stabilized inverse-probability weights, truncated at the 1st and 99th percentiles (0.39–2.09; 824 participants truncated), and overlap weights[49]. Balance was assessed with standardized mean differences. Weighted Fine-Gray models with robust standard errors estimated the subdistribution HR for top-quartile versus lower CHCHD6, and weighted Aalen–Johansen estimators gave the cumulative incidence of aSAH in each group (Table S6).

**E-values.** The E-value is the minimum strength of association, on the risk-ratio scale, that an unmeasured confounder would need with both the exposure and the outcome, conditional on the measured covariates, to fully explain away an observed association[20]. It was calculated as $RR + \sqrt{(RR \times (RR - 1))}$, treating the subdistribution HR as an approximate risk ratio because aSAH was rare (15-year cumulative incidence <0.3%).

### Supplemental Tables

**Table S1.** ICD-10 codes used for aSAH case ascertainment

| ICD-10 code | Description |
| --- | --- |
| I60 | Subarachnoid haemorrhage |
| I60.0 | Subarachnoid haemorrhage from carotid siphon and bifurcation |
| I60.1 | Subarachnoid haemorrhage from middle cerebral artery |
| I60.2 | Subarachnoid haemorrhage from anterior communicating artery |
| I60.3 | Subarachnoid haemorrhage from posterior communicating artery |
| I60.4 | Subarachnoid haemorrhage from basilar artery |
| I60.5 | Subarachnoid haemorrhage from vertebral artery |
| I60.6 | Subarachnoid haemorrhage from other intracranial arteries |
| I60.7 | Subarachnoid haemorrhage from intracranial artery, unspecified |
| I60.8 | Other subarachnoid haemorrhage |

Codes were searched in primary and secondary HES diagnoses and in underlying and contributory causes of death. I60.9 (subarachnoid haemorrhage, unspecified) and traumatic SAH (S06.6) were not included. Abbreviations: HES, Hospital Episode Statistics; ICD-10, International Classification of Diseases, 10th Revision.

**Table S2.** Sensitivity of the CHCHD6 association to the follow-up horizon (Fine-Gray screen and mediation analysis)

| Follow-up horizon | Events, cohort | Events, analyzed | Deaths, analyzed | CHCHD6 sHR per SD (95% CI) | p | q (BH) | NIE via CHCHD6 per 10,000 (95% CI) | Other proteins with $q < 0.05$ |
| --- | --- | --- | --- | --- | --- | --- | --- | --- |
| $\tau = 10$ years | 83 | 69 | 2,579 | 1.20 (1.06–1.37) | $4.3 \times 10^{-3}$ | 0.816 | 0.49 (0.01–1.09) | PTP4A3, RAP1A |
| $\tau = 12$ years | 109 | 93 | 3,540 | 1.19 (1.07–1.33) | $2.1 \times 10^{-3}$ | 0.519 | 0.58 (0.06–1.22) | None |
| **$\tau = 15$ years (primary)** | **129** | **108** | **4,532** | **1.23 (1.12–1.35)** | $1.6 \times 10^{-5}$ | **0.044** | **0.85 (0.18–1.65)** | **None** |
| Maximum (16.8 years) | 129 | 108 | 4,547 | 1.23 (1.12–1.35) | $1.6 \times 10^{-5}$ | 0.044 | Not estimated | None |

Each row repeats the full-panel Fine-Gray screen (2,721 proteins; death as a competing event; adjusted for age, biological sex, ancestry, diabetes, hypertension, dyslipidemia, and smoking status; cluster-robust standard errors) with follow-up truncated at the stated horizon, with Benjamini–Hochberg correction across the panel. sHRs are per SD increase in CHCHD6 NPX (SD 0.30 NPX). Events are incident aSAH events (cohort: all 52,923 participants); deaths are competing deaths; analyzed counts refer to the 43,376 participants with complete CHCHD6 and covariate data. NIE: natural indirect effect of a 10-year increase in age operating through CHCHD6 on the Aalen–Johansen cumulative incidence of aSAH at the stated horizon, with 95% CIs from 2,000 bootstrap resamples (p = 0.045, 0.026, and 0.009 at 10, 12, and 15 years). Because all aSAH events occurred within 15 years, extending follow-up to the maximum added only competing deaths and left the Fine-Gray estimates unchanged; mediation was not re-estimated at this horizon. PTP4A3 and RAP1A reached FDR significance at $\tau = 10$ years only. Abbreviations: BH, Benjamini–Hochberg; CI, confidence interval; FDR, false discovery rate; NIE, natural indirect effect; sHR, subdistribution hazard ratio.

**Table S3.** The 20 proteins with the smallest p-values in the primary Fine-Gray screen ($\tau = 15$ years)

| Rank | Protein | SD (NPX) | sHR per SD | 95% CI | sHR per NPX unit | p | q (BH) |
|---|---|---|---|---|---|---|---|
| **1** | **CHCHD6** | **0.30** | **1.23** | **1.12–1.35** | **2.00** | $\mathbf{1.63 \times 10^{-5}}$ | **0.044** |
| 2 | SIGLEC8 | 0.49 | 1.37 | 1.14–1.64 | 1.89 | $7.85 \times 10^{-4}$ | 0.62 |
| 3 | SERPINA1 | 0.08 | 1.16 | 1.06–1.27 | 5.89 | 0.0010 | 0.62 |
| 4 | CD101 | 0.45 | 0.78 | 0.66–0.91 | 0.57 | 0.0014 | 0.62 |
| 5 | HSD17B14 | 0.65 | 1.30 | 1.11–1.54 | 1.51 | 0.0014 | 0.62 |
| 6 | GNLY | 0.60 | 0.78 | 0.66–0.91 | 0.66 | 0.0016 | 0.62 |
| 7 | CEACAM5 | 0.75 | 1.27 | 1.09–1.48 | 1.38 | 0.0018 | 0.62 |
| 8 | NXPH1 | 0.43 | 1.16 | 1.06–1.28 | 1.42 | 0.0021 | 0.62 |
| 9 | FGF20 | 0.45 | 0.70 | 0.56–0.88 | 0.45 | 0.0022 | 0.62 |
| 10 | RUVBL1 | 1.14 | 0.74 | 0.60–0.90 | 0.77 | 0.0025 | 0.62 |
| 11 | NPTX2 | 0.41 | 1.41 | 1.13–1.76 | 2.33 | 0.0025 | 0.62 |
| 12 | NUDT15 | 0.53 | 1.18 | 1.06–1.32 | 1.37 | 0.0028 | 0.64 |
| 13 | PDZK1 | 0.47 | 1.28 | 1.08–1.50 | 1.67 | 0.0032 | 0.68 |
| 14 | ENPP7 | 0.98 | 1.31 | 1.09–1.57 | 1.31 | 0.0039 | 0.69 |
| 15 | TGFBR1 | 0.23 | 1.15 | 1.04–1.26 | 1.83 | 0.0039 | 0.69 |
| 16 | GFAP | 0.56 | 1.25 | 1.07–1.46 | 1.50 | 0.0041 | 0.69 |
| 17 | RAP1A | 0.71 | 1.18 | 1.05–1.32 | 1.26 | 0.0049 | 0.72 |
| 18 | PTP4A3 | 0.55 | 1.21 | 1.06–1.39 | 1.42 | 0.0050 | 0.72 |
| 19 | HMOX2 | 0.52 | 1.19 | 1.05–1.35 | 1.40 | 0.0050 | 0.72 |
| 20 | RRM2 | 0.57 | 1.17 | 1.05–1.30 | 1.31 | 0.0053 | 0.72 |

Fine-Gray subdistribution hazard models with death as a competing event, adjusted for age, biological sex, ancestry, diabetes, hypertension, dyslipidemia, and smoking status, with cluster-robust standard errors; Benjamini–Hochberg correction across 2,721 proteins. sHRs are per SD increase in each protein’s NPX (SD computed in that protein’s analysis sample); per-NPX-unit sHRs (a twofold higher relative abundance) are shown for reference but are not comparable across proteins because NPX spread differs between assays. Only CHCHD6 (bold) reached $q < 0.05$. The 10 proteins ranked 2–11 are labelled in Figure 1 of the main manuscript. Abbreviations as in Table S2.

**Table S4.** Additional sensitivity analyses ($\tau$ = 15 years)

**A.** Cumulative incidence of aSAH estimated with and without accounting for competing deaths (full cohort, n = 52,923)

| Years from baseline | 1 − Kaplan–Meier, per 10,000 (death censored) | Aalen–Johansen, per 10,000 (death as competing event) | Absolute difference, per 10,000 | Ratio |
| --- | --- | --- | --- | --- |
| 5 | 7.8 | 7.8 | 0.1 | 1.01 |
| 10 | 16.1 | 15.7 | 0.4 | 1.03 |
| 15 | 27.5 | 26.1 | 1.4 | 1.05 |

**B.** CHCHD6 association under alternative models and covariate sets

| Model | Covariates | N / events | HR (95% CI) | p |
| --- | --- | --- | --- | --- |
| **Fine-Gray, primary** | **Age, sex, ancestry, diabetes, hypertension, dyslipidemia, smoking** | **43,376 / 108** | **1.23 (1.12–1.35)** | $1.6×10^{-5}$ |
| Cause-specific Cox (death censored) | Primary set | 43,376 / 108 | 1.24 (1.11–1.39) | $1.6×10^{-4}$ |
| Fine-Gray, without hypertension and dyslipidemia | Age, sex, ancestry, diabetes, smoking | 43,376 / 108 | 1.23 (1.12–1.35) | $1.0×10^{-5}$ |
| Fine-Gray, men only[a] | Primary set minus sex | 19,926 / 41 | 1.29 (1.05–1.59) | 0.015 |
| Fine-Gray, women only | Primary set minus sex | 23,450 / 67 | 1.20 (1.10–1.31) | $2.7×10^{-5}$ |

HRs are per SD increase in CHCHD6 NPX (SD 0.30 NPX in the full analysis set, applied to all rows including the sex-specific models) and are subdistribution HRs for Fine-Gray models and cause-specific HRs for the Cox model. Fine-Gray models used cluster-robust standard errors; the Cox model used model-based standard errors.
[a]Ancestry was collapsed to White versus other in the men-only model because no Asian man and one Black man had an aSAH event; with three ancestry categories the estimate was nearly identical (HR per SD 1.29, 95% CI 1.05–1.59) but the model did not converge for the sparse ancestry levels. Abbreviations: CI, confidence interval; HR, hazard ratio.

**Table S5.** Kidney function analyses ($\tau$ = 15 years)

**A.** CHCHD6 association with adjustment for eGFR and in participants with normal kidney function

| Model | N / events | sHR per SD (95% CI) | sHR per NPX unit (95% CI) | p |
| --- | --- | --- | --- | --- |
| Primary covariates, eGFR subset | 41,185 / 106 | 1.24 (1.13–1.36) | 2.05 (1.50–2.79) | $5.6×10^{-6}$ |
| **+ eGFR, creatinine–cystatin C (linear)** | **41,185 / 106** | **1.23 (1.11–1.36)** | **2.01 (1.43–2.82)** | $\mathbf{5.1×10^{-5}}$ |
| + eGFR, creatinine only (linear) | 41,185 / 106 | 1.23 (1.12–1.36) | 2.02 (1.46–2.80) | $2.5×10^{-5}$ |
| + eGFR, creatinine–cystatin C (spline, 3 df) | 41,185 / 106 | 1.23 (1.12–1.35) | 2.00 (1.47–2.72) | $1.1×10^{-5}$ |
| eGFR ≥90 mL/min/1.73 $m^2$ only[a] | 26,577 / 55 | 1.31 (1.14–1.50) | 2.45 (1.55–3.89) | $1.3×10^{-4}$ |

Fine-Gray models with death as a competing event, adjusted for age, biological sex, ancestry, diabetes, hypertension, dyslipidemia, and smoking status, with cluster-robust standard errors. The eGFR subset comprises participants in the CHCHD6 complete-case set with creatinine–cystatin C eGFR. Per-SD estimates use the CHCHD6 SD in the eGFR subset (0.30 NPX). Adding eGFR changed the log HR by −2.6% and increased its standard error by a factor of 1.09; the eGFR coefficient itself was not significant (HR per 10 mL/min/1.73 $m^2$ 0.96, $p = 0.60$). Spline nonlinearity test $p = 0.66$. CHCHD6 × eGFR interaction (per 10 mL/min/1.73 $m^2$, log scale): 0.21, $p = 0.034$, i.e., a stronger CHCHD6 association at higher eGFR. [a]The model returned a convergence warning, most likely reflecting a sparse ancestry level in this subgroup; interpret with caution.

**B.** eGFR and risk of aSAH (models without CHCHD6)

| Model | N / events | HR (95% CI) | p |
| --- | --- | --- | --- |
| Fine-Gray, eGFR per 10 mL/min/1.73 $m^2$, eGFR subset | 41,185 / 106 | 0.92 (0.80–1.07) | 0.28 |
| Fine-Gray, eGFR per 10 mL/min/1.73 $m^2$, all participants with eGFR and covariates | 49,047 / 125 | 0.95 (0.83–1.07) | 0.38 |
| Fine-Gray, eGFR <60 vs ≥60 mL/min/1.73 $m^2$, eGFR subset | 41,185 / 106 | 1.86 (0.70–4.97) | 0.21 |
| Cause-specific Cox (death censored), eGFR per 10 mL/min/1.73 $m^2$, eGFR subset | 41,185 / 106 | 0.91 (0.79–1.05) | 0.18 |

Adjusted for the primary covariates. HRs are subdistribution HRs for Fine-Gray models and cause-specific HRs for the Cox model.

**C.** Full-panel Fine-Gray screen (2,721 proteins) in the eGFR subset, with and without eGFR adjustment

| Screen | CHCHD6 rank | CHCHD6 sHR per SD | CHCHD6 p | CHCHD6 q (BH) | Proteins with q < 0.05 |
| --- | --- | --- | --- | --- | --- |
| Primary covariates | 1 | 1.24 | $5.6×10^{-6}$ | 0.015 | 1 (CHCHD6) |
| Primary covariates + eGFR | 1 | 1.23 | $5.1×10^{-5}$ | 0.138 | 0 |

Across the 2,720 proteins estimated in both screens, the median absolute change in log HR with eGFR adjustment was 0.009 (IQR 0.003–0.034). Ranks 2–5 with eGFR adjustment: CEACAM5, HMOX2, RRM2, and NXPH1 (all $q > 0.2$).

**D.** Proteins reported by Renedo et al[13]

| Model | N, SLAMF1 / NINJ1 (events) | SLAMF1 HR per NPX (95% CI) | p | NINJ1 HR per NPX (95% CI) | p |
| --- | --- | --- | --- | --- | --- |
| Primary Fine-Gray screen (full analysis set) | 49,192 / 48,962 | 1.09 (0.84–1.41) | 0.52 | 1.09 (0.83–1.44) | 0.52 |
| eGFR subset, cause-specific Cox | 39,302 / 39,153 (103) | 1.19 (0.88–1.60) | 0.26 | 1.17 (0.89–1.54) | 0.26 |
| eGFR subset, cause-specific Cox + eGFR | 39,302 / 39,153 (103) | 1.15 (0.85–1.56) | 0.36 | 1.16 (0.88–1.53) | 0.28 |
| eGFR subset, Fine-Gray | 39,302 / 39,153 (103) | 1.17 (0.87–1.57) | 0.29 | 1.17 (0.88–1.54) | 0.28 |
| eGFR subset, Fine-Gray + eGFR | 39,302 / 39,153 (103) | 1.14 (0.86–1.51) | 0.37 | 1.16 (0.87–1.54) | 0.30 |

Adjusted for the primary covariates. In the primary screen, the HR per SD was 1.06 (95% CI 0.89–1.26) for SLAMF1 and 1.06 (0.89–1.25) for NINJ1 ($q > 0.99$ for both).

**E.** Mediation of the effect of a 10-year increase in age through CHCHD6 in the eGFR subset (cases per 10,000 at 15 years)

| Model | Age → CHCHD6, β per 10 years (NPX) | NDE (95% CI) | NIE via CHCHD6 (95% CI) | TE (95% CI) |
| --- | --- | --- | --- | --- |
| Primary covariates | +0.033 ($p = 4.8×10^{−65}$) | 8.32 (1.72 to 15.5) | 0.93 (0.26 to 1.74) | 9.25 (2.83 to 16.2) |
| Primary covariates + eGFR (descriptive) | −0.012 ($p = 6.5×10^{−9}$) | 7.74 (0.23 to 15.5) | −0.34 (−0.73 to −0.06) | 7.40 (−0.08 to 15.2) |

Aalen–Johansen pseudo-observation mediation as in the primary analysis (2,000 bootstrap resamples, pseudo-observations recomputed within each resample). Without other covariates, the age coefficient for CHCHD6 was 0.0047 NPX per year ($p < 10^{−100}$) without eGFR and −0.0003 NPX per year ($p = 0.17$) with eGFR (eGFR coefficient −0.058 NPX per 10 mL/min/1.73 $m^2$). Because eGFR is affected by age, natural effects are not identified with eGFR in the model, and the second row is shown only to describe how the age–CHCHD6 association depends on kidney function. Abbreviations: NDE, natural direct effect; NIE, natural indirect effect; TE, total effect; other abbreviations as in Table S2.

**Table S6.** Propensity-score-weighted analyses and E-values (eGFR subset, 41,185 participants, 106 events)

**A.** Covariate balance: standardized mean differences, top-quartile versus lower CHCHD6

| Covariate | Unweighted | Stabilized IPW | Overlap weights |
| --- | --- | --- | --- |
| Age (per 10 years) | 0.242 | 0.020 | 0.000 |
| Female sex | −0.173 | −0.022 | 0.000 |
| Ancestry: White | 0.070 | 0.006 | 0.000 |
| Ancestry: Asian | −0.022 | 0.001 | 0.000 |
| Ancestry: Black | −0.076 | −0.010 | 0.000 |
| Diabetes | 0.170 | 0.010 | 0.000 |
| Hypertension | 0.287 | 0.016 | 0.000 |
| Dyslipidemia | 0.240 | 0.012 | 0.000 |
| Former smoker | 0.073 | 0.004 | 0.000 |
| Current smoker | 0.049 | 0.010 | 0.000 |
| eGFR (per 10 mL/min/1.73 $m^2$) | −0.564 | −0.028 | 0.000 |

Overlap weights balance the means of covariates in the propensity-score model exactly by construction.

**B.** Subdistribution HR for top-quartile versus lower CHCHD6

| Model | sHR (95% CI) | p | E-value, point (lower CI) |
| --- | --- | --- | --- |
| Unweighted, unadjusted | 1.82 (1.23–2.69) | 0.0028 | — |
| Unweighted, covariate-adjusted (including eGFR) | 1.70 (1.10–2.62) | 0.016 | 2.79 (1.43) |
| **Stabilized IPW** | **1.86 (1.21–2.84)** | **0.0043** | **3.12 (1.73)** |
| Overlap weights | 1.65 (1.09–2.49) | 0.017 | 2.69 (1.40) |

**C.** Weighted cumulative incidence of aSAH (per 10,000)

| Weighting | Years | Lower three quartiles | Top quartile | Difference |
| --- | --- | --- | --- | --- |
| Stabilized IPW | 10 | 15.3 | 21.9 | 6.6 |
| Stabilized IPW | 15 | 23.5 | 42.7 | 19.1 |
| Overlap weights | 10 | 16.1 | 21.2 | 5.1 |
| Overlap weights | 15 | 25.4 | 40.9 | 15.5 |

**D.** E-values for the continuous CHCHD6 association (per SD)

| Model | sHR per SD (95% CI) | E-value, point | E-value, lower CI |
| --- | --- | --- | --- |
| Primary (43,376 / 108) | 1.23 (1.12–1.35) | 1.77 | 1.49 |
| eGFR-adjusted (41,185 / 106) | 1.23 (1.11–1.36) | 1.77 | 1.47 |

Propensity score from logistic regression on age, biological sex, ancestry, diabetes, hypertension, dyslipidemia, smoking status, and creatinine–cystatin C eGFR; top quartile defined as CHCHD6 >0.1565 NPX (10,298 participants). Weighted Fine-Gray models used robust standard errors. E-values computed as $RR + \sqrt{(RR \times (RR - 1))}$ with the sHR as an approximate risk ratio. Abbreviations: IPW, inverse-probability weights; sHR, subdistribution hazard ratio.

### Supplemental Figures

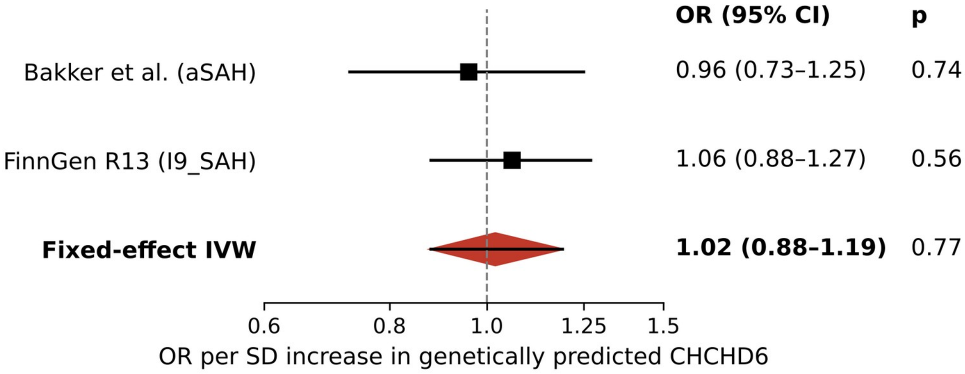


**Figure S1.** Two-sample Mendelian randomization of plasma CHCHD6 and subarachnoid hemorrhage

Wald-ratio estimates using the single cis-pQTL instrument rs66763569 (UKB-PPP; $\beta = -0.305$ SD per effect allele, $F \approx 950$) against two outcome samples that exclude UK Biobank participants: aneurysm-confirmed aSAH from Bakker et al. (UK Biobank excluded) and register-coded nontraumatic SAH from FinnGen Release 13 (I9_SAH). The diamond shows the fixed-effect inverse-variance-weighted meta-analysis. Odds ratios are per standard-deviation increase in genetically predicted plasma CHCHD6; horizontal lines are 95% confidence intervals. Abbreviations: IVW, inverse-variance weighted; OR, odds ratio; pQTL, protein quantitative trait locus; SAH, subarachnoid hemorrhage.

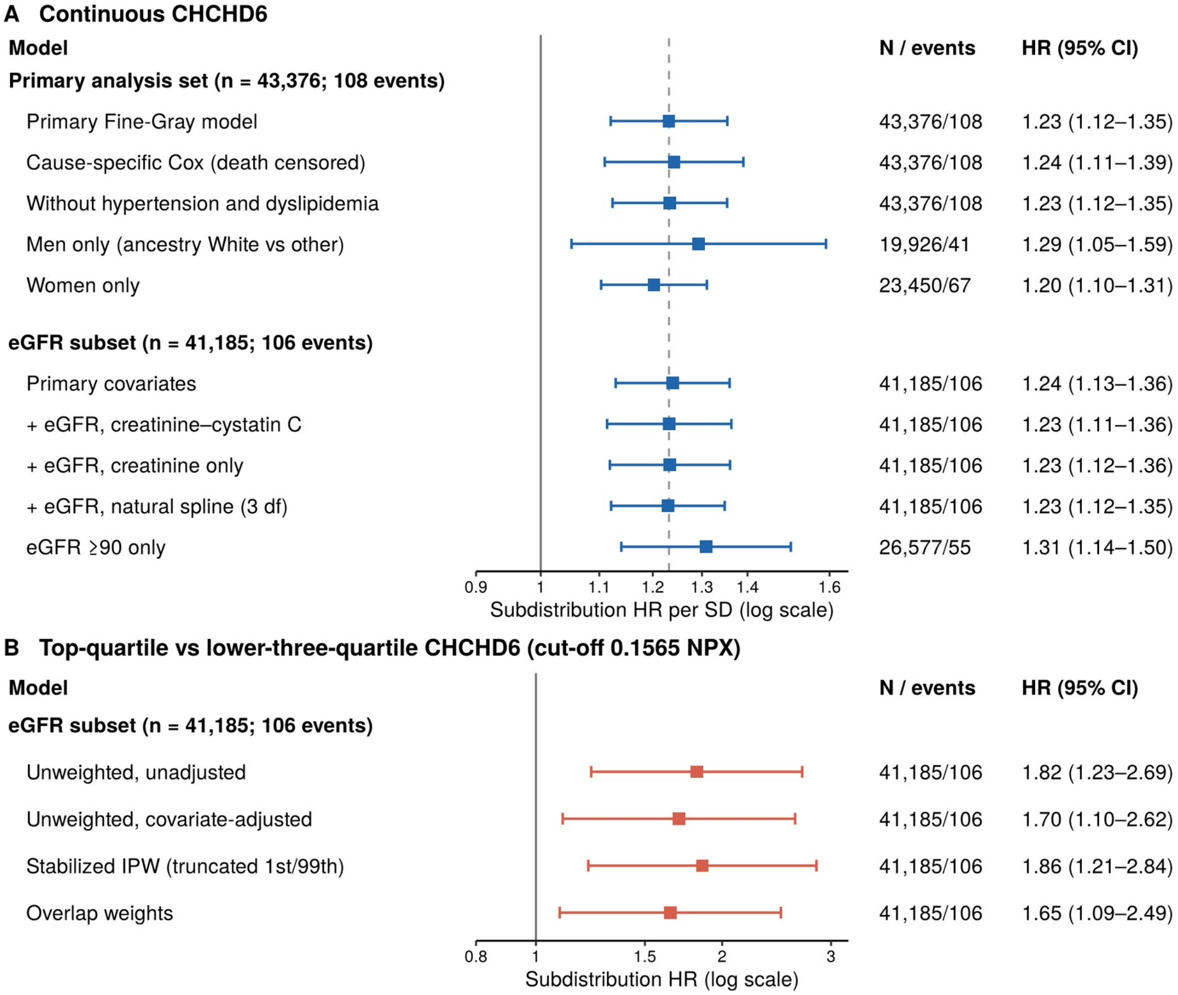


**Figure S2.** CHCHD6 and incident aSAH across sensitivity analyses

(A) Hazard ratio per SD increase in CHCHD6 in the primary analysis set (43,376 participants; 108 events) and in the subset with creatinine–cystatin C eGFR (41,185 participants; 106 events), under alternative models, covariate sets, sex strata, eGFR adjustment, and restriction to eGFR ≥90 mL/min/1.73 $m^2$. Per-SD estimates use the CHCHD6 SD in the corresponding analysis set (0.30 NPX in both); the dashed line marks the primary estimate. Estimates are subdistribution HRs from Fine-Gray models, except for the cause-specific Cox model. (B) Subdistribution HR for top-quartile (>0.1565 NPX) versus lower-three-quartile CHCHD6, unweighted and with propensity-score weights. Horizontal lines are 95% confidence intervals; x-axes are on a log scale. Values are given in Supplemental Tables S4–S6. Abbreviations: eGFR, estimated glomerular filtration rate; HR, hazard ratio; IPW, inverse-probability weights.

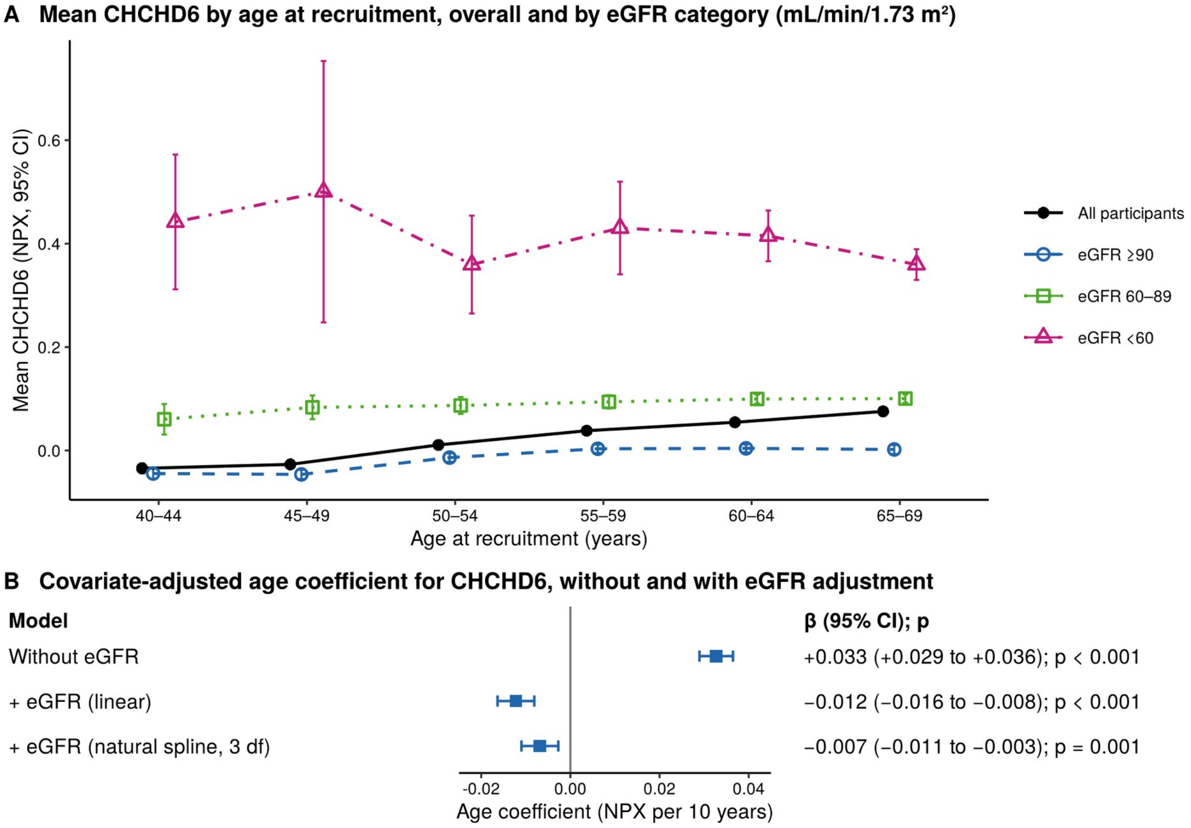


**Figure S3.** CHCHD6 by age and kidney function (eGFR subset, n = 41,185)

(A) Mean CHCHD6 (NPX, with 95% confidence intervals) by 5-year age band at recruitment in all participants and within eGFR categories (≥90 mL/min/1.73 $m^2$, n = 26,577; 60–89, n = 13,747; <60, n = 861). CHCHD6 levels differ markedly by kidney function, and the rise with age seen in the full sample is attenuated within eGFR categories, consistent with the shift toward lower eGFR at older ages. The smallest age band (eGFR <60, ages 40–44 years) included 15 participants. (B) Age coefficient for CHCHD6 (NPX per 10 years, 95% CI, heteroskedasticity-robust standard errors) from linear regression adjusted for biological sex, ancestry, diabetes, hypertension, dyslipidemia, and smoking status, without eGFR and with linear or natural-spline (3 df) adjustment for creatinine–cystatin C eGFR. Abbreviations as in Figure S2; NPX, normalized protein expression.

### Reporting Checklists

The completed STROBE checklist and STROBE-MR checklist follow on the next pages. Line numbers refer to the continuously line-numbered manuscript.

### STROBE Statement—checklist of items that should be included in reports of observational studies

| | Item No. | Recommendation | Line No. | Relevant text from manuscript |
|---|---|---|---|---|
| **Title and abstract** | 1 | (*a*) Indicate the study’s design with a commonly used term in the title or the abstract | 1–3, 31–38 | Title: "…A Competing-Risk Screening Analysis of the UK Biobank." Abstract Methods: UK Biobank participants followed from a single baseline blood draw (prospective population-based cohort). |
| | | (*b*) Provide in the abstract an informative and balanced summary of what was done and what was found | 26–50 | Structured abstract (Background, Methods, Results, Conclusions) giving the setting, outcome definition, main estimate with 95% CI, the kidney-function sensitivity analysis and the exploratory mediation result. |
| **Introduction** | | | | |
| Background/rationale | 2 | Explain the scientific background and rationale for the investigation being reported | 74–112 | Introduction, paragraphs 1–4: burden of aSAH, limits of rupture-risk prediction, post-rupture proteomic studies, and the prior UK Biobank Cox analysis that did not account for competing mortality. |

| | | | | |
|---|---|---|---|---|
| Objectives | 3 | State specific objectives, including any prespecified hypotheses | 100–112 | Introduction, last paragraph: "using a competing-risks framework that accounts for competing mortality, we sought to determine whether plasma proteins measured before any cerebrovascular event are associated with incident aSAH and, as an exploratory aim, whether any such protein mediates the effect of age on aSAH risk." Discovery screen; no protein-specific hypothesis was prespecified. |
| **Methods** | | | | |
| Study design | 4 | Present key elements of study design early in the paper | 117–136 | Methods, Data Source and Study Population: retrospective analysis of the prospective UK Biobank cohort; full-cohort time-to-event analysis without case–control sampling. |
| Setting | 5 | Describe the setting, locations, and relevant dates, including periods of recruitment, exposure, follow-up, and data collection | 117–152 | UK Biobank recruitment 2006–2010; single baseline blood draw at the assessment visit; follow-up through linked hospital and death-registry records to December 31, 2022 (maximum 16.8 years), with a primary horizon of 15 years |

| | | | | |
|---|---|---|---|---|
| | | | | (Methods, Outcome Definition and Follow-Up). |
| Participants | 6 | (*a*) *Cohort study*—Give the eligibility criteria, and the sources and methods of selection of participants. Describe methods of follow-up<br>*Case-control study*—Give the eligibility criteria, and the sources and methods of case ascertainment and control selection. Give the rationale for the choice of cases and controls<br>*Cross-sectional study*—Give the eligibility criteria, and the sources and methods of selection of participants | 124–152 | Participants with baseline Olink proteomics; excluded if SAH, death or loss to follow-up was dated before baseline. Follow-up from baseline to incident aSAH, death (competing event), loss to follow-up including withdrawal, or censoring (Methods; Supplemental Methods S2). |
| | | (*b*) *Cohort study*—For matched studies, give matching criteria and number of exposed and unexposed<br>*Case-control study*—For matched studies, give matching criteria and the number of controls per case | — | Not applicable (no matching). |
| Variables | 7 | Clearly define all outcomes, exposures, predictors, potential confounders, and effect modifiers. Give diagnostic criteria, if applicable | 139–167 | Outcome: incident aSAH, ICD-10 I60–I60.8 (I60.9 excluded) in hospital and death records (Methods; Table S1). Exposures: 2,721 plasma proteins (NPX). Potential confounders: age, sex, ancestry, diabetes, hypertension, dyslipidemia, smoking status (Supplemental Methods S5). Effect modifier tested: smoking. Competing event: death. |

| | | | | |
| --- | --- | --- | --- | --- |
| Data sources/ measurement | 8* | For each variable of interest, give sources of data and details of methods of assessment (measurement). Describe comparability of assessment methods if there is more than one group | 117–152 | Olink Explore proximity extension assay on a single baseline plasma sample; Hospital Episode Statistics and death-registry linkage; covariates from baseline questionnaires and medication records (Supplemental Methods S1–S5); eGFR from serum creatinine and cystatin C (Supplemental Methods S7). The same methods applied to all participants. |
| Bias | 9 | Describe any efforts to address potential sources of bias | 155–223, 407–449 | Competing-risks (Fine-Gray) models to avoid bias from treating death as censoring; FDR correction; sensitivity analyses (follow-up horizon, cause-specific Cox, sex-specific models, eGFR adjustment, propensity-score weighting, E-values); outcome misclassification and residual confounding discussed in Limitations. |
| Study size | 10 | Explain how the study size was arrived at | 124–136, 245–254 | All eligible UK Biobank participants with baseline proteomics were included; no sample-size calculation (fixed resource). 52,923 participants; |

| | |
|---|---|
| | 43,376 with complete CHCHD6 and covariate data. |

Continued on next page

| | | | | |
|---|---|---|---|---|
| Quantitative variables | 11 | Explain how quantitative variables were handled in the analyses. If applicable, describe which groupings were chosen and why | 155–206 | Proteins analyzed as continuous NPX values with HRs per SD; age per 10 years in the mediation analysis; eGFR per 10 mL/min/1.73 $m^2$ (linear and natural spline) and an eGFR ≥90 subgroup; CHCHD6 top quartile vs lower three quartiles (cut-off 0.1565 NPX) for the propensity-score analysis (Supplemental Methods S7). |
| Statistical methods | 12 | (*a*) Describe all statistical methods, including those used to control for confounding | 155–223 | Fine-Gray subdistribution hazard models with cluster-robust SEs and Benjamini–Hochberg FDR; adjustment for prespecified confounders; Aalen–Johansen pseudo-observation mediation with bootstrap CIs; propensity-score weighting and E-values; two-sample Mendelian randomization (Wald ratio, fixed-effect IVW). |
| | | (*b*) Describe any methods used to examine subgroups and interactions | 168–186 | Protein × smoking interaction (2-df Wald test, Fine-Gray and CIF scales); men and women analyzed separately; eGFR ≥90 subgroup and CHCHD6 × eGFR interaction (Table S5). |
| | | (*c*) Explain how missing data were addressed | 124–136, 585–589 | Complete-case analysis without imputation (Methods, Data Source and Study Population); missing |

| | | | | |
|---|---|---|---|---|
| | | | | counts in Table 1 footnote and Supplemental Methods S5. |
| | | (*d*) *Cohort study*—If applicable, explain how loss to follow-up was addressed<br><br>*Case-control study*—If applicable, explain how matching of cases and controls was addressed<br><br>*Cross-sectional study*—If applicable, describe analytical methods taking account of sampling strategy | 139–152 | Loss to follow-up (including withdrawal) treated as censoring; death as a competing event; administrative censoring at December 31, 2022. |
| | | (*e*) Describe any sensitivity analyses | 168–182 | Follow-up horizons of 10 and 12 years and maximum follow-up; 1 − Kaplan–Meier vs Aalen–Johansen; cause-specific Cox model; sex-specific models; eGFR adjustment (two equations, spline), eGFR ≥90 subgroup, eGFR-adjusted full screen, propensity-score weighting and E-values. |
| **Results** | | | | |
| Participants | 13* | (a) Report numbers of individuals at each stage of study—eg numbers potentially eligible, examined for eligibility, confirmed eligible, included in the study, completing follow-up, and analysed | 245–267 | 53,013 participants with Olink data; 52,923 eligible after exclusions; 43,376 with complete CHCHD6 and covariate data analyzed (108 events); 41,185 in the eGFR subset (106 events). |
| | | (b) Give reasons for non-participation at each stage | 245–254; Supplemental Methods S2, S5 | 90 excluded for event dates before baseline; 8,426 without a CHCHD6 measurement; covariate missingness listed in Supplemental |

| | | | | |
| --- | --- | --- | --- | --- |
| | | | | Methods S5. |
| | | (c) Consider use of a flow diagram | — | No flow diagram; numbers at each stage are reported in Results and Supplemental Methods S2 and S5. |
| Descriptive data | 14* | (a) Give characteristics of study participants (eg demographic, clinical, social) and information on exposures and potential confounders | 584–589 | Table 1: age, sex, ancestry, diabetes, hypertension, dyslipidemia, smoking status and follow-up by incident aSAH status. |
| | | (b) Indicate number of participants with missing data for each variable of interest | 585–589 | Table 1 footnote: missing ancestry ($n = 995$), smoking status ($n = 255$) and diabetes ($n = 228$); CHCHD6 not available for 8,426 (Supplemental Methods S5). |
| | | (c) *Cohort study*—Summarise follow-up time (eg, average and total amount) | 245–254 | Median follow-up 13.8 years (IQR 13.1–14.5); maximum 16.8 years. |
| Outcome data | 15* | *Cohort study*—Report numbers of outcome events or summary measures over time | 245–254 | 129 incident aSAH events within 15 years (median 7.5 years after the blood draw) and 5,668 competing deaths; 108 events among the 43,376 analyzed participants. |
| | | *Case-control study*—Report numbers in each exposure category, or summary measures of exposure | — | Not applicable (cohort study). |
| | | *Cross-sectional study*—Report numbers of outcome events or summary measures | — | Not applicable (cohort study). |
| Main results | 16 | (*a*) Give unadjusted estimates and, if applicable, confounder-adjusted estimates and their precision (eg, 95% confidence interval). Make clear which confounders were adjusted for and why they were included | 256–267, 590–597 | Adjusted subdistribution HR per SD 1.23 (95% CI 1.12–1.35), $q = 0.044$; confounders listed in Methods. Unadjusted estimate for |

| | | | |
| --- | --- | --- | --- |
| | | | top-quartile vs lower CHCHD6: sHR 1.82 (1.23–2.69), Table S6. |
| | (*b*) Report category boundaries when continuous variables were categorized | 286–297; Supplemental Methods S7 | CHCHD6 top-quartile cut-off 0.1565 NPX; eGFR categories ≥90, 60–89 and <60 mL/min/1.73 $m^2$ (Supplemental Methods S7, Tables S5–S6, Figure S3). |
| | (*c*) If relevant, consider translating estimates of relative risk into absolute risk for a meaningful time period | 299–313, 598–606 | Absolute scale: a 10-year age increase was associated with 9.5 additional aSAH cases per 10,000 over 15 years, about 0.8 per 10,000 through CHCHD6; weighted 15-year cumulative incidence by CHCHD6 group in Table S6. |

Continued on next page

| | | | | |
|---|---|---|---|---|
| Other analyses | 17 | Report other analyses done—eg analyses of subgroups and interactions, and sensitivity analyses | 269–332 | Horizon, model and sex-specific analyses; kidney-function and propensity-score analyses; smoking interaction; exploratory mediation; Mendelian randomization (Tables S2–S6, Figures S1–S3). |
| **Discussion** | | | | |
| Key results | 18 | Summarise key results with reference to study objectives | 335–345 | Discussion, first paragraph. |
| Limitations | 19 | Discuss limitations of the study, taking into account sources of potential bias or imprecision. Discuss both direction and magnitude of any potential bias | 407–449 | Limitations: single measurement; modest event counts and covariate-dependent FDR significance; outcome misclassification; associational design (E-value) and inconclusive single-instrument MR; generalizability. |
| Interpretation | 20 | Give a cautious overall interpretation of results considering objectives, limitations, multiplicity of analyses, results from similar studies, and other relevant evidence | 346–404, 451–454 | Discussion, paragraphs 2–5, and Conclusions: findings described as hypothesis-generating, with multiple testing, sensitivity analyses and the kidney-function findings taken into account. |
| Generalisability | 21 | Discuss the generalisability (external validity) of the study results | 445–449 | Fifth limitation: predominantly European-ancestry, relatively healthy volunteer cohort; relative (NPX) protein quantification. |
| **Other information** | | | | |

| | | | | |
| --- | --- | --- | --- | --- |
| Funding | 22 | Give the source of funding and the role of the funders for the present study and, if applicable, for the original study on which the present article is based | 463–464 | Sources of Funding: None. UK Biobank is an independent resource; the funders of UK Biobank had no role in this analysis. |

*Give information separately for cases and controls in case-control studies and, if applicable, for exposed and unexposed groups in cohort and cross-sectional studies.

**Note:** An Explanation and Elaboration article discusses each checklist item and gives methodological background and published examples of transparent reporting. The STROBE checklist is best used in conjunction with this article (freely available on the Web sites of PLoS Medicine at http://www.plosmedicine.org/, Annals of Internal Medicine at http://www.annals.org/, and Epidemiology at http://www.epidem.com/). Information on the STROBE Initiative is available at www.strobe-statement.org.

### STROBE-MR checklist of recommended items to address in reports of Mendelian randomization studies[1] [2]

| Item No. | Section | Checklist item | Line No. | Relevant text from manuscript |
| --- | --- | --- | --- | --- |
| 1 | **TITLE and ABSTRACT** | Indicate Mendelian randomization (MR) as the study’s design in the title and/or the abstract if that is a main purpose of the study | 208–223 | MR is a secondary analysis of the single protein identified in the primary competing-risks screen; it is not named in the title or abstract and is described in Methods ("Genetic Triangulation via Mendelian Randomization") and Results ("Mendelian Randomization"). |
| | **INTRODUCTION** | | | |
| 2 | **Background** | Explain the scientific background and rationale for the reported study. What is the exposure? Is a potential causal relationship between exposure and outcome plausible? Justify why MR is a helpful method to address the study question | 83–88, 208–223, 358–385 | Introduction: earlier MR studies of smoking and blood pressure in SAH. Methods: MR was planned "as an additional test of causality" for any protein significant in the mediation analysis. Discussion: biological plausibility of CHCHD6 (mitochondrial stress, cellular injury, immune-cell activation involving the vessel wall). |
| 3 | **Objectives** | State specific objectives clearly, including pre-specified causal hypotheses (if any). State that MR is a method that, under specific assumptions, intends to estimate causal effects | 100–112, 208–223 | Primary objective: plasma proteins associated with incident aSAH (Introduction, last paragraph). MR objective: test whether genetically predicted plasma CHCHD6 is associated with aSAH. There was no prespecified directional causal hypothesis. MR is presented as estimating a causal effect only under its assumptions (Fourth limitation). |
| | **METHODS** | | | |
| 4 | **Study design and data sources** | Present key elements of the study design early in the article. Consider including a table listing sources of data for all phases of the study. For each data source contributing to the analysis, describe the following: | 208–223; Supplemental Methods S6 | Two-sample, single-instrument cis-MR using summary statistics. Exposure: UKB-PPP (instrument selection and variant–CHCHD6 association). Outcomes: Bakker et al. aSAH GWAS with UK Biobank excluded, and FinnGen Release 13 (I9_SAH). Data sources are listed in Methods and Supplemental Methods S6; no separate table. |
| | a) | Setting: Describe the study design and the underlying population, if possible. Describe the setting, locations, and relevant dates, including periods of recruitment, exposure, follow-up, and data collection, when available. | 208–223, 315–332 | Exposure: UKB-PPP plasma proteomics in UK Biobank participants (Olink). Outcomes: (1) Bakker et al. 2020 GWAS meta-analysis of intracranial aneurysm cohorts (aSAH-only, UK Biobank-excluded summary statistics; cohorts as described in ref 30); (2) FinnGen Release 13, Finnish biobank |

| | | | | | |
|---|---|---|---|---|---|
| | | | | | participants with nationwide register follow-up. Recruitment and follow-up dates are given in the source publications (refs 16, 30, 31). |
| | | b) | Participants: Give the eligibility criteria, and the sources and methods of selection of participants. Report the sample size, and whether any power or sample size calculations were carried out prior to the main analysis | 208–223 | Bakker et al.: cases with an intracranial aneurysm confirmed by imaging or surgery (case and control counts in ref 30). FinnGen: I9_SAH from hospital-discharge and cause-of-death codes for nontraumatic SAH, 4,365 cases and 446,966 controls. No power or sample-size calculation was performed; sample sizes were fixed by the available summary statistics. |
| | | c) | Describe measurement, quality control and selection of genetic variants | 208–223, 315–332 | We searched OpenGWAS (4,489 datasets including INTERVAL and Suhre), its gpmap resource, UKB-PPP, deCODE and Fenland for a genome-wide significant cis-pQTL. CHCHD6 was not measured on the SomaScan platforms (INTERVAL, Suhre, Fenland); in deCODE it had only a secondary signal at a locus assigned to PLXNA1. Selected instrument: rs66763569 (UKB-PPP), EAF ≈0.17, ~5 kb upstream of CHCHD6 on 3q21. Genotyping QC as performed in the source studies. |
| | | d) | For each exposure, outcome, and other relevant variables, describe methods of assessment and diagnostic criteria for diseases | 208–223 | Exposure: plasma CHCHD6 measured by Olink proximity extension assay (NPX, SD units) in UKB-PPP. Outcomes: aSAH with aneurysm confirmed by imaging or surgery (Bakker); register-coded nontraumatic SAH, ICD-10 I60 and earlier-revision equivalents, without aneurysm confirmation (FinnGen I9_SAH). |
| | | e) | Provide details of ethics committee approval and participant informed consent, if relevant | 229–233 | Standard Protocol Approvals, Registrations, and Patient Consents: the MR analysis used publicly available, de-identified summary statistics; ethics approval and consent were obtained by the original studies. UK Biobank: North West Multi-centre Research Ethics Committee (11/NW/0382). |
| 5 | **Assumptions** | | Explicitly state the three core IV assumptions for the main analysis (relevance, independence and exclusion restriction) as well assumptions for any additional or sensitivity analysis | 315–332, 433–444 | The three core IV assumptions are not listed by name. Relevance: F ≈950. Independence: addressed only through the cis design and outcome samples external to UK Biobank. Exclusion restriction: considered through colocalization with PLXNA1 DNA methylation (H4 ≈0.90), and the Fourth limitation notes that the instrument may not be specific to CHCHD6. No |

| | | | | | |
|---|---|---|---|---|---|
| | | | | | additional analyses requiring further assumptions. |
| 6 | **Statistical methods: main analysis** | | Describe statistical methods and statistics used | 208–223 | Wald ratio in each outcome sample; fixed-effect inverse-variance-weighted (IVW) meta-analysis across the two non-overlapping outcome samples. |
| | | a) | Describe how quantitative variables were handled in the analyses (i.e., scale, units, model) | 315–332; Supplemental Methods S6 | Exposure per SD of plasma CHCHD6 (UKB-PPP $\beta$ in SD units); outcome as log odds. Estimates reported as odds ratios per SD increase in genetically predicted plasma CHCHD6. |
| | | b) | Describe how genetic variants were handled in the analyses and, if applicable, how their weights were selected | Supplemental Methods S6 | Single cis-variant, so no weighting or clumping was needed. Variant–outcome associations were aligned to the same effect allele as the variant–exposure association. |
| | | c) | Describe the MR estimator (e.g. two-stage least squares, Wald ratio) and related statistics. Detail the included covariates and, in case of two-sample MR, whether the same covariate set was used for adjustment in the two samples | 208–223; Supplemental Methods S6 | Wald ratio = variant–outcome log OR ÷ variant–exposure $\beta$; 95% CIs and p values reported; fixed-effect IVW pooling. Covariates as adjusted in each published GWAS; summary statistics were used as published, so a common covariate set could not be imposed across samples. |
| | | d) | Explain how missing data were addressed | — | Not applicable: summary-level data; the single instrument was available in both outcome datasets. |
| | | e) | If applicable, indicate how multiple testing was addressed | — | Single protein and single instrument tested; no correction for multiple testing. |
| 7 | **Assessment of assumptions** | | Describe any methods or prior knowledge used to assess the assumptions or justify their validity | 315–332 | Relevance: F-statistic computed as $(\beta/SE)^2 \approx 950$, so weak-instrument bias is negligible. Sample overlap: avoided by using UKB-PPP only for the exposure and outcome samples that exclude UK Biobank. Pleiotropy: colocalization showed the signal is shared with PLXNA1 DNA methylation (H4 $\approx 0.90$); pleiotropy-robust methods were not possible with one instrument. |
| 8 | **Sensitivity analyses and additional analyses** | | Describe any sensitivity analyses or additional analyses performed (e.g. comparison of effect estimates from different approaches, independent replication, bias analytic techniques, validation of instruments, simulations) | 315–332 | Independent replication across two outcome samples with different phenotype definitions (aneurysm-confirmed aSAH and register-coded SAH), reported separately and pooled. No other |

| | | | | | |
|---|---|---|---|---|---|
| | | | | | sensitivity analyses (single instrument). |
| 9 | **Software and pre-registration** | | | | |
| | | a) | Name statistical software and package(s), including version and settings used | 224–227 | R version 4.6.0 (Methods). All analysis code, including package versions, will be released in a public GitHub repository upon publication (Data Availability). |
| | | b) | State whether the study protocol and details were pre-registered (as well as when and where) | 208–223 | Not pre-registered. Methods state that MR was planned for any protein reaching significance in the mediation analysis. |
| | **RESULTS** | | | | |
| 10 | **Descriptive data** | | | | |
| | | a) | Report the numbers of individuals at each stage of included studies and reasons for exclusion. Consider use of a flow diagram | 208–223 | FinnGen: 4,365 cases and 446,966 controls. Bakker et al. and UKB-PPP: sample sizes as reported in the source publications (refs 16, 30); individual-level exclusions are not available for summary-level data. No flow diagram. |
| | | b) | Report summary statistics for phenotypic exposure(s), outcome(s), and other relevant variables (e.g. means, SDs, proportions) | — | Not available for summary-level data. Phenotypic characteristics of the observational cohort are in Table 1. |
| | | c) | If the data sources include meta-analyses of previous studies, provide the assessments of heterogeneity across these studies | — | The Bakker GWAS is a meta-analysis of multiple cohorts; between-cohort heterogeneity is reported in the source publication (ref 30) and was not reassessed. |
| | | d) | For two-sample MR:<br>i. Provide justification of the similarity of the genetic variant-exposure associations between the exposure and outcome samples<br>ii. Provide information on the number of individuals who overlap between the exposure and outcome studies | 208–223, 315–332, 433–444 | (i) Similarity of the variant–exposure association between the exposure sample (UKB-PPP, UK) and the outcome samples (Bakker meta-analysis cohorts; FinnGen, Finland) was assumed, not tested; differences in phenotype definition and population are acknowledged in the Fourth limitation (ref 46). (ii) No participant overlap: both outcome samples exclude UK Biobank participants. |
| 11 | **Main results** | | | | |
| | | a) | Report the associations between genetic variant and exposure, and between genetic variant and outcome, preferably on an interpretable scale | 315–332; Figure S1 | Variant–exposure: $\beta = -0.305$ SD per effect allele (SE 0.0099, $p = 1.6 \times 10^{-208}$). Variant–outcome associations were taken from the published summary statistics and are not tabulated |

| | | | | | |
|---|---|---|---|---|---|
| | | | | | separately; the resulting Wald-ratio ORs are reported. |
| | | b) | Report MR estimates of the relationship between exposure and outcome, and the measures of uncertainty from the MR analysis, on an interpretable scale, such as odds ratio or relative risk per SD difference | 315–332; Figure S1 | OR per SD of genetically predicted CHCHD6: Bakker aSAH 0.96 (95% CI 0.73–1.25, $p = 0.74$); FinnGen SAH 1.06 (0.88–1.27, $p = 0.56$); fixed-effect IVW 1.02 (0.88–1.19, $p = 0.77$). |
| | | c) | If relevant, consider translating estimates of relative risk into absolute risk for a meaningful time period | — | Not applicable (no evidence of a causal effect). |
| | | d) | Consider plots to visualize results (e.g. forest plot, scatterplot of associations between genetic variants and outcome versus between genetic variants and exposure) | Figure S1 | Forest plot of Wald-ratio estimates by outcome sample and the pooled IVW estimate. |
| 12 | **Assessment of assumptions** | | | | |
| | | a) | Report the assessment of the validity of the assumptions | 315–332, 433–444 | F ≈950 supports relevance. Colocalization with PLXNA1 methylation (H4 ≈0.90) means the instrument may not be specific to CHCHD6, a possible violation of the exclusion restriction (Results; Fourth limitation). |
| | | b) | Report any additional statistics (e.g., assessments of heterogeneity across genetic variants, such as $I^2$, Q statistic or E-value) | — | Not applicable: one variant, so heterogeneity statistics across variants ($I^2$, Q) cannot be calculated. |
| 13 | **Sensitivity analyses and additional analyses** | | | | |
| | | a) | Report any sensitivity analyses to assess the robustness of the main results to violations of the assumptions | 433–444; Supplemental Methods S6 | Not possible with a single instrument (MR-Egger, weighted median and similar methods require multiple variants); stated in Supplemental Methods S6 and the Fourth limitation. |
| | | b) | Report results from other sensitivity analyses or additional analyses | 315–332 | Separate estimates for aneurysm-confirmed aSAH (Bakker) and register-coded SAH (FinnGen). |
| | | c) | Report any assessment of direction of causal relationship (e.g., bidirectional MR) | — | Not performed (no bidirectional or reverse MR). |
| | | d) | When relevant, report and compare with estimates from non-MR analyses | 433–444 | Fourth limitation: on a common per-SD scale, the upper confidence limit of the pooled genetic estimate (OR 1.19) lies just below the |

| | | | | | |
|---|---|---|---|---|---|
| | | | | | observational estimate (sHR 1.23); differences in instrument, outcome definition and estimand (case–control OR vs subdistribution HR) limit direct comparison. |
| | | e) | Consider additional plots to visualize results (e.g., leave-one-out analyses) | — | Not applicable (single variant; leave-one-out not possible). |
| | **DISCUSSION** | | | | |
| 14 | **Key results** | | Summarize key results with reference to study objectives | 335–345, 433–444 | Discussion, first paragraph (observational finding). MR result summarized in the Fourth limitation as inconclusive rather than refuting. |
| 15 | **Limitations** | | Discuss limitations of the study, taking into account the validity of the IV assumptions, other sources of potential bias, and imprecision. Discuss both direction and magnitude of any potential bias and any efforts to address them | 433–444 | Fourth limitation: single cis-instrument precluding pleiotropy-robust methods; possible non-specificity (PLXNA1 methylation); outcome samples differing from the cohort in phenotype definition and population; case–control design that does not account for competing mortality; a multi-instrument analysis in a cohort with a comparable aSAH phenotype is needed. |
| 16 | **Interpretation** | | | | |
| | | a) | Meaning: Give a cautious overall interpretation of results in the context of their limitations and in comparison with other studies | 386–404, 433–444, 451–454 | MR described as "inconclusive rather than refuting"; the CHCHD6 finding is presented as hypothesis-generating and requiring independent replication (Conclusion). Comparison with other UK Biobank and MR studies of SAH (Discussion). |
| | | b) | Mechanism: Discuss underlying biological mechanisms that could drive a potential causal relationship between the investigated exposure and the outcome, and whether the gene-environment equivalence assumption is reasonable. Use causal language carefully, clarifying that IV estimates may provide causal effects only under certain assumptions | 358–385 | Discussion: possible mechanisms (mitochondrial stress, cellular injury, immune-cell activation involving the vessel wall). Causal language is limited to the MR assumptions; gene–environment equivalence is not discussed separately. |
| | | c) | Clinical relevance: Discuss whether the results have clinical or public policy relevance, and to what extent they inform effect sizes of possible interventions | 335–345, 451–454 | Potential use of biomarkers for rupture-risk stratification (Discussion, first paragraph). The MR results do not inform the effect size of any intervention; the finding requires validation before clinical application. |
| 17 | **Generalizability** | | Discuss the generalizability of the study results (a) to other populations, (b) across other exposure periods/timings, and (c) across other levels of exposure | 433–444, 445– | Fifth limitation: predominantly European-ancestry, relatively healthy volunteer cohort. MR outcome samples differ from the UK cohort in population |

| | | | | |
|---|---|---|---|---|
| | | | 449 | (Fourth limitation); the instrument reflects lifelong genetic differences in CHCHD6 at one locus, so results may not apply to other ancestries or to short-term changes in CHCHD6. |
| | **OTHER INFORMATION** | | | |
| 18 | **Funding** | Describe sources of funding and the role of funders in the present study and, if applicable, sources of funding for the databases and original study or studies on which the present study is based | 463–464 | Sources of Funding: None. Source studies: UK Biobank, FinnGen and the intracranial aneurysm GWAS consortium (acknowledged in Acknowledgments). |
| 19 | **Data and data sharing** | Provide the data used to perform all analyses or report where and how the data can be accessed, and reference these sources in the article. Provide the statistical code needed to reproduce the results in the article, or report whether the code is publicly accessible and if so, where | 235–242, 456–462 | Data Availability: UK Biobank data by application; MR outcome summary statistics publicly available from the original publication (ref 30) and from FinnGen (ref 31); all analysis code to be released on GitHub on publication. |
| 20 | **Conflicts of Interest** | All authors should declare all potential conflicts of interest | 465–466 | Disclosures: None. |

This checklist is copyrighted by the Equator Network under the Creative Commons Attribution 3.0 Unported (CC BY 3.0) license.


1. Skrivankova VW, Richmond RC, Woolf BAR, Yarmolinsky J, Davies NM, Swanson SA, et al. Strengthening the Reporting of Observational Studies in Epidemiology using Mendelian Randomization (STROBE-MR) Statement. JAMA. 2021;under review.

2. Skrivankova VW, Richmond RC, Woolf BAR, Davies NM, Swanson SA, VanderWeele TJ, et al. Strengthening the Reporting of Observational Studies in Epidemiology using Mendelian Randomisation (STROBE-MR): Explanation and Elaboration. BMJ. 2021;375:n2233.
